# The shape of relief: cluster-free EEG microstates, unlike band power, follow the analgesic course of neuromodulation within single patients

**DOI:** 10.64898/2026.12.14.26370456

**Authors:** Daria Kleeva, Yulia Kochenkova, Anastasia Afonina, Gurgen Soghoyan, Olga Grigoreva, Nikita Kozulin, Artur Biktimirov

**Affiliations:** Center for Cybernetic Medicine and Neuroprosthetics, Federal Center of Brain Research and Neurotechnologies, Federal Medical and Biological Agency, Moscow, Russia

**Keywords:** EEG microstates, neuromodulation, chronic pain, phantom limb pain, beta oscillations, biomarkers

## Abstract

Tracking slowly evolving brain states within a single electroencephalographic (EEG) recording is essential for objective monitoring in clinical neuroscience and neuromodulation. Over prolonged sessions, vigilance and impedance changes produce gradual drift, whereas electrical stimulation can shift global oscillatory amplitude without clinical benefit. EEG microstates remove global amplitude by normalising scalp potential maps, yet classical discrete clustering forces smooth spatial transitions into rigid class boundaries. Which components of microstate representations genuinely outperform band power and spatial covariance on the same recordings, and under which confounds, has remained unclear. Here we show that a cluster-free second-moment matrix of narrow-band, unit-norm peak topographies, combined with first-difference noise whitening, separates gradual cortical reorganisation from session drift and non-analgesic stimulation gain within single patients. Across multi-source simulations, an independent sustained thermal-pain dataset (***n* = 12**), and clinical neurostimulation sessions for phantom limb pain (***n* = 6**), this representation tracks analgesic transitions where band power, spatial covariance, and classical microstates fail or mistake stimulation sensation for relief. Off-diagonal topographical rotations drive this advantage without fixing a cluster count, recovering smooth dipolar sources and a shared midline beta-band signature of analgesia that transfers untrained across patients. These findings indicate that slowly evolving internal states unfold as continuous rotations within a low-dimensional scalp-potential subspace rather than uniform power shifts or jumps between discrete microstate classes. Calibrated solely on resting state anchors without decoder training, this framework provides a practical foundation for single-patient stimulator programming, adaptive closed-loop neuromodulation, and longitudinal monitoring of slow brain-state transitions.

## 1 Introduction

Electroencephalographic (EEG) microstates describe the scalp potential field as a sequence of quasi-stable spatial topographies (Lehmann et al. 1987; Pascual-Marqui et al. 1995; Michel and Koenig 2018). Because every topography is scaled to unit norm before analysis, microstates separate the spatial configuration of the scalp field from its overall amplitude. This property has motivated clinical studies in which microstate parameters shifted during chronic and experimental pain even when conventional band power did not (Ta Dinh et al. 2019; May et al. 2021; Qiu et al. 2023). At the same time, methodological evaluations have shown that classical microstate coverage tracks alpha amplitude variability (Croce et al. 2020), that sequence periodicity reflects rotating alpha phase patterns (von Wegner et al. 2021), that standard complexity measures are reproduced by first-order Markov surrogates (von Wegner et al. 2024), and that broadband microstates perform similarly to spectral ratios when tracking drowsiness (Comsa et al. 2019). Which mathematical components of microstate representations provide a genuine advantage over band power and spatial covariance, and under which experimental confounds that advantage appears, remains largely untested on the same recordings.

This question becomes acute when tracking a slowly changing internal state within a single recording session, as required during anaesthetic induction and emergence (Purdon et al. 2013; Chennu et al. 2016; Artoni et al. 2022) or during neurostimulation for chronic pain (Joosten and Franken 2020; Strand et al. 2021; Witjes et al. 2023; Kleeva et al. 2024). Within a single session, two confounds systematically distort EEG markers. First, elapsed time introduces slow monotonic drifts (driven by drowsiness, habituation, or electrode impedance changes) that can dwarf the neural correlate of the clinical state (Tagliazucchi and Laufs 2014). Comparing static resting blocks recorded at different times in a session therefore risks decoding elapsed time rather than clinical state. Second, an active intervention such as electrical neurostimulation or a pharmacological agent can directly shift overall oscillatory amplitude even when it produces no clinical relief (Bentley et al. 2016; Witjes et al. 2023). Any EEG feature that retains global amplitude will then track the presence of stimulation rather than the therapeutic state.

Classical microstate analysis also faces two structural limitations for tracking gradual within-session change. First, clustering peak maps into a fixed number K of discrete templates imposes hard boundaries and commits the analysis to a single template count: a smooth rotation in the relative expression of cortical patterns leaves hard labels unchanged until peaks cross a decision boundary, and even graded template projections can miss rotations misaligned with the chosen K centroids. Second, narrow-band studies have demonstrated that theta, alpha, and beta oscillations exhibit distinct topographies and largely independent dynamics (Férat et al. 2022), yet broadband clustering blends these rhythms into a single sequence dominated by alpha power.

To overcome both the experimental confounds and these clustering limitations, we introduce a transparent within-subject framework for tracking slowly evolving brain states from narrow-band EEG (Fig. 1). Its logic rests on four conceptual principles. First, instead of contrasting static resting snapshots separated in time, we exploit opposite-course transitions in which an intervention drives the target state up in one block and down in another, so that the genuine state correlates in reverse direction while monotonic session drift continues along the same axis. Second, instead of assigning peaks to discrete clusters, we capture the complete, amplitude-free spatial geometry of scalp topographies continuously across canonical frequency bands, preserving smooth topographical rotations without choosing a cluster count or a target frequency band beforehand. Third, we normalise multivariate trends against short-timescale window-to-window noise so that curved or saturating clinical courses remain detectable. Fourth, we evaluate directional reversal directly within single subjects using an opposition score paired with exact small-sample randomisation tests (Kratochwill and Levin 2010).

**Fig. 1.**
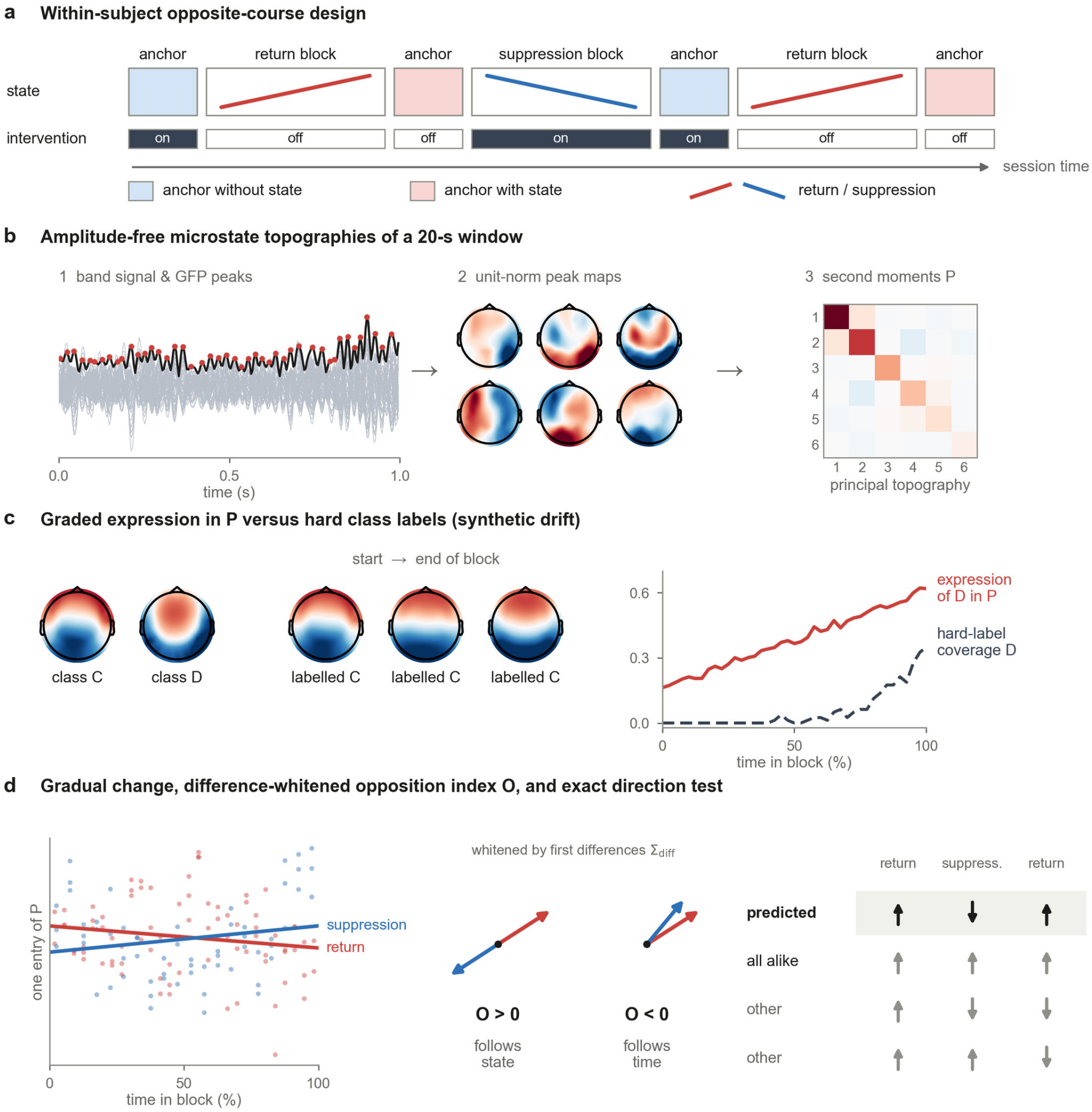
Methodological framework. a Within-subject opposite-course design combining constant resting anchors with gradual return and suppression blocks. b Extraction of the amplitude-free microstate topography matrix *P* = ⟨*xx*^⊤^⟩ from band-limited GFP peaks in a 20-s window, expressed in the subject’s resting principal topographies. c Graded expression in P versus hard class labels on a synthetic continuous drift between canonical classes C and D: hard-label coverage remains near zero until maps cross the class boundary, whereas *m*^⊤^*_D_ Pm_D_* rises linearly throughout the block. d Within-block linear slopes (left), geometric meaning of the difference-whitened opposition index O (centre), and exact block-direction permutation assignments for three blocks (right).

We test this framework across three complementary tiers. First, realistic multi-source simulations verify statistical calibration, probe linear and nonlinear trajectories, and map out exactly when amplitude-free topographies outperform band power and spatial covariance, both in detection accuracy and in recovering ground-truth cortical sources. Second, an independent public dataset of sustained thermal pain and aversive sound in healthy volunteers (Champagne et al. 2026) tests whether the framework detects graded pain while resisting spontaneous within-session drift, between-run baseline shifts, and spatial noise. Third, a clinical cohort of six patients from our study receiving implanted neurostimulation for phantom limb pain (PLP) provides a proof-of-principle demonstration of within-patient analgesic tracking, dissociation from non-analgesic stimulation sensation, spatial interpretability relative to conventional spectral analyses, and cross-patient consistency.

## 2 Materials and Methods

### 2.1 General methodological framework

Key terms used throughout the paper are summarised in Table 1 and defined in context below.

**Table 1.** Terms and definitions used in the framework.

| **Term** | **Definition** |
|---|---|
| Resting anchor | Resting-state recording under a constant intervention setting (eyes-open 2-min segments analysed; eyes-closed used as positive control). |
| Gradual block | Continuous eyes-open recording starting with an intervention switch and lasting until the state stabilises (8–35 min in the clinical cohort). |
| Return / suppression block | Gradual block in which the target state is expected to increase (return) or decrease (suppression). |
| GFP peak & peak map | Local maximum of global field power (spatial standard deviation across electrodes) and the instantaneous scalp map scaled to unit ℓ<sub>2</sub> norm (amplitude discarded). |
| Principal topographies | Leading orthonormal spatial eigenvectors of a subject’s eyes-open resting peak maps in one band (a fixed, block-independent coordinate basis). |
| Microstate topographies (P) | Window-wise second-moment matrix *P* = ⟨*xx*<sup>⊤</sup>⟩ of unit-norm peak maps expressed in the subject’s principal topographies. |
| Map expression | For any unit map m, the quadratic form *m*<sup>⊤</sup>*Pm* ∈ [0, 1]: mean squared spatial correlation of window peak maps with m. |
| Difference-whitened slope (*z<sub>b</sub>*) | Within-block linear slope vector of a feature family whitened by the Ledoit–Wolf first-difference noise covariance Σ̂<sub>diff</sub>. |
| Opposition index (O) | Minus the mean cosine between return-block and suppression-block slope vectors: O > 0 follows the state; O < 0 follows time on task. |

#### 2.1.1 Opposite-course design, band-agnostic starting point, and feature families

The framework operates on within-subject recordings combining two block types: resting anchors (short resting-state recordings acquired under constant intervention settings) and gradual blocks (continuous eyes-open recordings initiated by an intervention switch and lasting until the state stabilises; Fig. 1a). Gradual blocks are paired into return blocks, in which the target state is expected to increase, and suppression blocks, in which it is expected to subside. Processes driven purely by elapsed session time (drowsiness, habituation, electrode drift) progress in the same direction across all blocks, whereas neural correlates of the target state reverse direction between return and suppression blocks. Control subjects in whom the intervention fails to modulate the state isolate direct intervention effects and time on task.

All features were computed in non-overlapping 20-s windows within three canonical narrow frequency bands (theta, 4–8 Hz; alpha, 8–13 Hz; and beta, 13–30 Hz) and concatenated a priori into a single multi-band representation for the primary analysis. Starting band-agnostically across all three bands serves two methodological purposes. In chronic pain, neuromodulation, and other slowly evolving states, prior EEG studies have reported modulations across theta, alpha, and beta frequencies without a single universally established carrying rhythm (Ploner et al. 2017; Mussigmann et al. 2022; Witjes et al. 2023; Kleeva et al. 2024); because the carrying frequency band is not known in advance, committing the primary analysis to a pre-specified three-band vector avoids post-hoc band selection and multiple-testing inflation. Additionally, comparing the multi-band index against subsequent single-band decompositions directly tests whether the representation remains resilient when uninformative bands accompany the active rhythm. Each feature was scaled by its within-anchor standard deviation during eyes-open rest so that all coordinates entered in comparable resting-noise units.

##### Amplitude-free microstate topographies (P)

Following the initial GFP-sampling stage of microstate analysis (Pascual-Marqui et al. 1995) while omitting hard clustering (Fig. 1b–c), we identified local maxima of the band-limited global field power (GFP peaks, where GFP is the instantaneous spatial standard deviation across electrodes) and normalised each instantaneous scalp vector to unit *ℓ*_2_ norm (‖*x*‖_2_ = 1), yielding an amplitude-free peak map. Within each 20-s window, the distribution of peak maps was summarised by the symmetric, polarity-invariant second-moment matrix *P* = ⟨*xx*^⊤^⟩ (microstate topographies), averaged over all GFP peaks in the window. For any candidate unit scalp topography m (‖*m*‖_2_ = 1), the quadratic form *m*^⊤^ *Pm* ∈ [0, 1] defines its map expression (the window-averaged squared spatial correlation between peak maps and m), capturing graded shifts in topographical composition even when peaks never cross a discrete cluster boundary (Fig. 1c). To avoid estimating 2,080 electrode-pair entries per band, P was projected onto the subject’s principal topographies: the leading *d_b_* orthonormal spatial eigenvectors of eyes-open resting peak maps in band b, computed solely from resting anchors and never from gradual blocks. Up to *d_b_* ≤ 6 axes were retained per band (bounded by the numerical rank of the cleaned signal, capturing 93.1–100% of resting peak-map variance across all patients and bands). The feature vector comprised the upper-triangular entries of P across the three bands (with off-diagonal entries weighted by 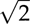 to preserve the Frobenius inner product).

##### Exploratory patient-specific microstate maps (graded and classical)

As an exploratory bridge linking the cluster-free matrix P back to conventional microstate analysis, K = 5 patient-specific template maps per band were fitted to each subject’s resting GFP peaks by polarity-invariant modified k-means clustering. From these five maps, we extracted three comparison families: (1) classical hard-labelled microstate parameters (coverage, occurrence rate, and mean duration of each class); (2) graded map expression (*m_k_*^⊤^ *Pm_k_* for each map k = 1, …, 5); and (3) graded map shares, obtained by normalising the five expressions in each window to sum to one.

##### Spectral and covariance baselines

Five benchmark families were computed on the exact same 20-s windows and bands: (1) absolute log band power at all 64 electrodes; (2) relative log band power (each band minus broadband 4–30 Hz log power at every electrode); (3) normalised power topography (log power at each electrode minus the spatial mean across electrodes within the same band), which strips global band amplitude and is therefore the closest spectral counterpart to P; (4) regional power and spectral ratios (mean log power in frontal, central, and posterior regions per band plus global theta/alpha and beta/alpha log ratios); and (5) spatial covariance in the cleaned signal subspace mapped to the Riemannian tangent space at the mean resting covariance (Barachant et al. 2012), which preserves both amplitude and all time samples rather than unit-norm GFP peaks.

##### Ablation of matrix P and cluster-count sensitivity

Because graded map shares on fixed templates also evaluate projections of P (*m_k_*^⊤^ *Pm_k_*), it is important to establish why retaining the full cluster-free matrix P is necessary rather than simply computing graded shares on a handful of resting k-means templates. Specifically, a fixed set of templates can become sensitive to the arbitrary choice of cluster count K and can miss continuous topographical rotations that occur between resting axes. To test this mechanism directly, we split the upper triangle of P into its diagonal entries (*P*_diag_, measuring variance along each fixed resting principal axis *u_j_*) and its strictly off-diagonal entries (*P*_offdiag_, measuring cross-axis covariance and smooth rotations between resting principal topographies *u_j_* and *u_k_*). In parallel, we swept the cluster count *K* ∈ {4, 5, 6, 7, 8} for patient-specific modified k-means clustering, re-evaluating graded shares, graded expression, and classical hard labels identically at each K. This ablation was performed in the clinical cohort and cross-checked against matched decompositions in simulations and the public sustained-pain dataset.

#### 2.1.2 Gradual change, difference-based whitening, and opposition index

For each gradual block b and feature vector *x_t_* (*t* = 1, …, *T_b_*), every feature was regressed linearly on normalised within-block time *u_t_* ∈ [−0.5, +0.5] to obtain a raw change vector *β_b_* (change from start to end of the block; Fig. 1d). Because EEG features correlate strongly across electrodes and principal coordinates, combining slopes into an interpretable multivariate direction requires whitening by the noise covariance Σ of window-level fluctuations (Walther et al. 2016; Diedrichsen and Kriegeskorte 2017).

A subtle bias arises if Σ is estimated from linear-regression residuals: whenever a real state trajectory is nonlinear (for example, rapid initial pain return followed by a plateau), the systematic curvature enters the linear residuals, selectively inflating the estimated noise variance along the very state direction being tested and suppressing the signal-to-noise ratio along that axis. To avoid this self-suppression bias without assuming a parametric curve shape, we estimated window-to-window noise covariance from consecutive within-block first differences (von Neumann et al. 1941; Rice 1984),

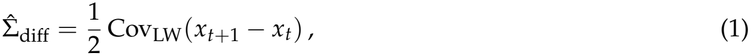

pooled across all consecutive within-block window pairs of a subject and regularised with analytical Ledoit–Wolf linear shrinkage (Ledoit and Wolf 2004). Any smooth trend (linear or curved) changes negligibly between adjacent 20-s windows and cancels in *x_t_*_+1_ − *x_t_*, leaving an unbiased estimate of short-timescale feature covariance. Each block’s change vector was then whitened and scaled by the regressor spread to form the difference-whitened slope 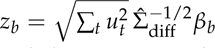. As a whitening-free sensitivity check, we also computed plain difference-standardised slopes using only the diagonal of Σ̂_diff_.

To compare opposite-course blocks, the opposition index O of a subject was defined as minus the mean cosine between return-block and suppression-block slope vectors (Fig. 1d):

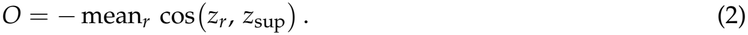

Splitting any return–suppression pair into its common part *t* = (*z_r_* + *z*_sup_)/2 and its reversing part *a* = (*z_r_*− *z*_sup_)/2 yields the identity

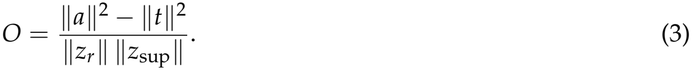

Thus O > 0 whenever the component reversing with the state exceeds the component shared across blocks (time on task, drowsiness, drift), whereas O < 0 when monotonic time drift dominates. Because any direct amplitude effect of the intervention also reverses between return and suppression blocks and therefore enters a, comparing amplitude-free against amplitude-bearing feature families directly separates state-specific spatial reorganisation from global intervention gain.

#### 2.1.3 Exact statistical tests and held-out block trajectories

In small within-subject cohorts, asymptotic tests are inappropriate; instead, we used two exact randomisation tests (Kratochwill and Levin 2010) and report the smallest attainable p-value alongside every result:

1. *Exact group contrast.* The difference in mean O between clinical responders and non-responders was evaluated across all C(6, 3) = 20 partitions of six patients into two groups of three. Complete separation (all three responders above all three controls) yields the smallest attainable one-sided p = 1/20 = 0.05.
2. *Exact test of predicted block directions.* Assigning expected direction signs *s_b_* ∈ {+1, −1} to every informative block (return +1, suppression −1), the group alignment statistic

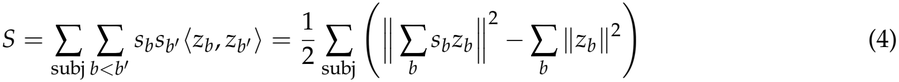

measures agreement between block inner products and predicted signs, analogous to representational similarity analysis (Kriegeskorte et al. 2008). Because globally flipping all signs of a subject leaves S unchanged, a subject contributes 4 distinct assignments for three blocks and 2 for two blocks (Fig. 1d). Across three responders with 3, 3, and 2 informative blocks, there are 4 × 4 × 2 = 32 joint assignments, giving a smallest attainable p = 1/32 = 0.031 (or 1/64 = 0.016 when the third block of Order B is also included).

To visualise within-block slopes without circularity, every 20-s window of block b was projected onto the leave-one-block-out axis defined solely by the other blocks of the same patient, *w*_−*b*_ = ∑_*b*′≠*b*_ *s*_*b*′_ *z*_*b*′_, oriented so that positive values denote the pain-return direction.

### 2.2 Simulations

The generative simulation pipeline is illustrated in Fig. 2a. We simulated 64-channel narrow-band EEG (8–13 Hz, sampled at 125 Hz) as a linear mixture of five cortical sources whose scalp topographies were derived from the leading five resting alpha topographies of one clinical participant, preserving realistic spatial overlap across electrodes. Because real oscillatory EEG exhibits smooth, temporally autocorrelated background fluctuations rather than independent white noise, each source’s log amplitude fluctuated continuously around baseline via mean-reverting stochastic fluctuations (Ornstein–Uhlenbeck processes, which pull amplitudes smoothly back toward baseline at a controlled correlation timescale). Specifically, background fluctuations combined two physiologically realistic timescales, a fast component (4-s time constant, mimicking brief spontaneous bursts) and a slow component (60-s time constant, mimicking minute-scale waxing and waning), split into a global fluctuation shared across all five sources (SD 0.22 fast, 0.05 slow) and independent source-specific fluctuations (SD 0.16 fast, 0.05 slow). These parameters were calibrated directly to reproduce empirical 20-s window noise, map-share variance, lag-1 autocorrelation (+0.06 to +0.14 vs. +0.02 to +0.22 in patients), and leading noise-mode variance fraction (0.26 for P, 0.85 for log power).

**Fig. 2.**
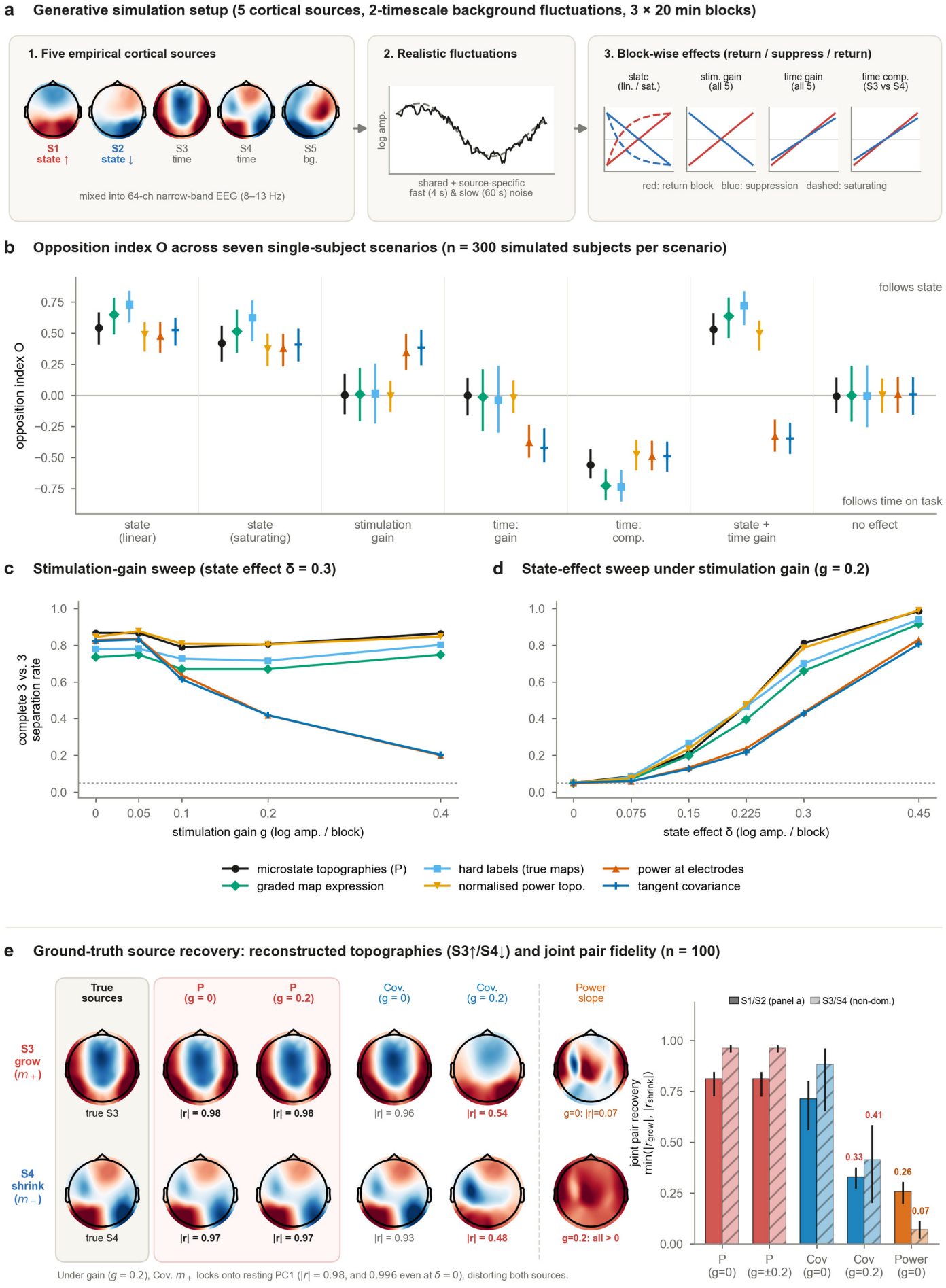
Simulation benchmark (n = 300 simulated subjects per condition, difference-whitened). a Generative simulation pipeline: five empirical cortical sources mixed into 64-channel narrow-band EEG (1), modulated by shared and source-specific two-timescale continuous background fluctuations (2) and block-wise state, stimulation-gain, and time-drift trajectories across three 20-min blocks (3). b Median and interquartile range of the opposition index O across seven scenarios for six feature families. c Fraction of 4,000 simulated 6-subject studies achieving complete 3-vs-3 group separation as stimulation gain g increases in all six subjects (*δ* = 0.3 in responders). d Separation rate across state effect size *δ* at fixed stimulation gain g = 0.2 (dashed line: nominal 5% level). e Ground-truth source recovery (n = 100 simulated subjects, *δ* = 0.3). Left: true generative scalp topographies of the non-dominant state pair (growing S3, *m*_+_; shrinking S4, *m*_−_) compared against polarity-aligned group reconstructions from P, spatial covariance, and electrode log-power slopes at g = 0 and g = 0.2 (median single-subject |r| below each map). P recovers both dipolar sources identically regardless of gain, spatial covariance latches onto the resting background mode (rest PC1, |r| = 0.98, and 0.996 even at *δ* = 0) and distorts both sources under gain, and electrode power loses dipolar polarity at g = 0 before saturating uniformly positive across the scalp at g = 0.2. Right: joint pair recovery min (|*r*_grow_|, |*r*_shrink_|) across both the dominant pair from panel a (S1/S2, solid) and the non-dominant pair (S3/S4, hatched; power bars show |r| with the growing source). Full values across all six regimes (including g = −0.2 and *δ* = 0 controls) appear in Supplementary Table 1.

Each simulated subject underwent three 20-min gradual blocks (return, suppression, return) analysed identically to the clinical pipeline. Four block-wise manipulations were combined across seven scenarios (300 subjects per scenario; Fig. 2a): (1) a linear state effect (*δ* = 0.3 log-amplitude exchange between sources 1 and 2, shifting source-1 GFP share by ≈ 1.5 percentage points per block, matching the lower range of patients); (2) a saturating nonlinear state following 1 − *e*^−^*^u^*^/0.25^ over normalised block time *u* ∈ [0, 1] with the same endpoint change (*δ* = 0.3), testing sensitivity under strong curvature; (3) stimulation gain (g = 0.2), reversing global amplitude across all five sources identically; (4) time-on-task gain (k = 0.4), drifting global amplitude monotonically across all blocks; (5) time-on-task composition drift (c = 0.3), exchanging sources 3 and 4 monotonically in all blocks; (6) combined state plus time gain (*δ* = 0.3, k = 0.4); and (7) a null scenario with no effects. Six feature families were compared (P, graded expression of the five true maps, hard-label coverage of the five true maps, normalised power topography, log electrode power, and tangent-space covariance), supplemented by the P-matrix ablation (*P*_full_, *P*_offdiag_, and *P*_diag_) at *δ* = 0.3, g = 0.2. Study-level null calibration (20,000 draws of 3 responders vs. 3 controls) and power sweeps over *g* ∈ [0, 0.4] and *δ* ∈ [0, 0.45] (4,000 draws each; 64 direction assignments, minimum p = 1/64 = 0.016) quantified false-positive control and separation performance. Finally, to test topographical source fidelity directly under known ground truth (n = 100 subjects per regime), we measured the spatial correlation |r| between each method’s estimated change maps and the true generative scalp topographies across both the dominant baseline pair (S1/S2 at g = 0, +0.2, and −0.2, plus a zero-state gain control *δ* = 0, g = +0.2) and a non-dominant pair (S3/S4 at g = 0 and +0.2), evaluating both individual source fidelity, joint pair recovery (the minimum |r| across the growing and shrinking sources), and lock-in onto the leading resting-state covariance mode (rest PC1).

### 2.3 Public sustained-pain dataset

To test the framework on independent healthy-volunteer EEG without implanted stimulation, we analysed the public OpenNeuro sustained-pain dataset ds008349 (Champagne et al. 2026). EEG was recorded from 63 electrodes referenced to FCz at a sampling rate of 1,000 Hz. Participants received sustained noxious thermal stimulation and sustained aversive auditory stimulation following an identical nine-plateau step sequence (44–64 s per plateau at 50, 150, 100, 50, 150, 100, 150, 50, and 100% of individually calibrated intensity; four rising and four falling transitions within an ≈ 8-min run; Fig. 3a), recorded once with continuous intensity rating and once passively.

**Fig. 3.**
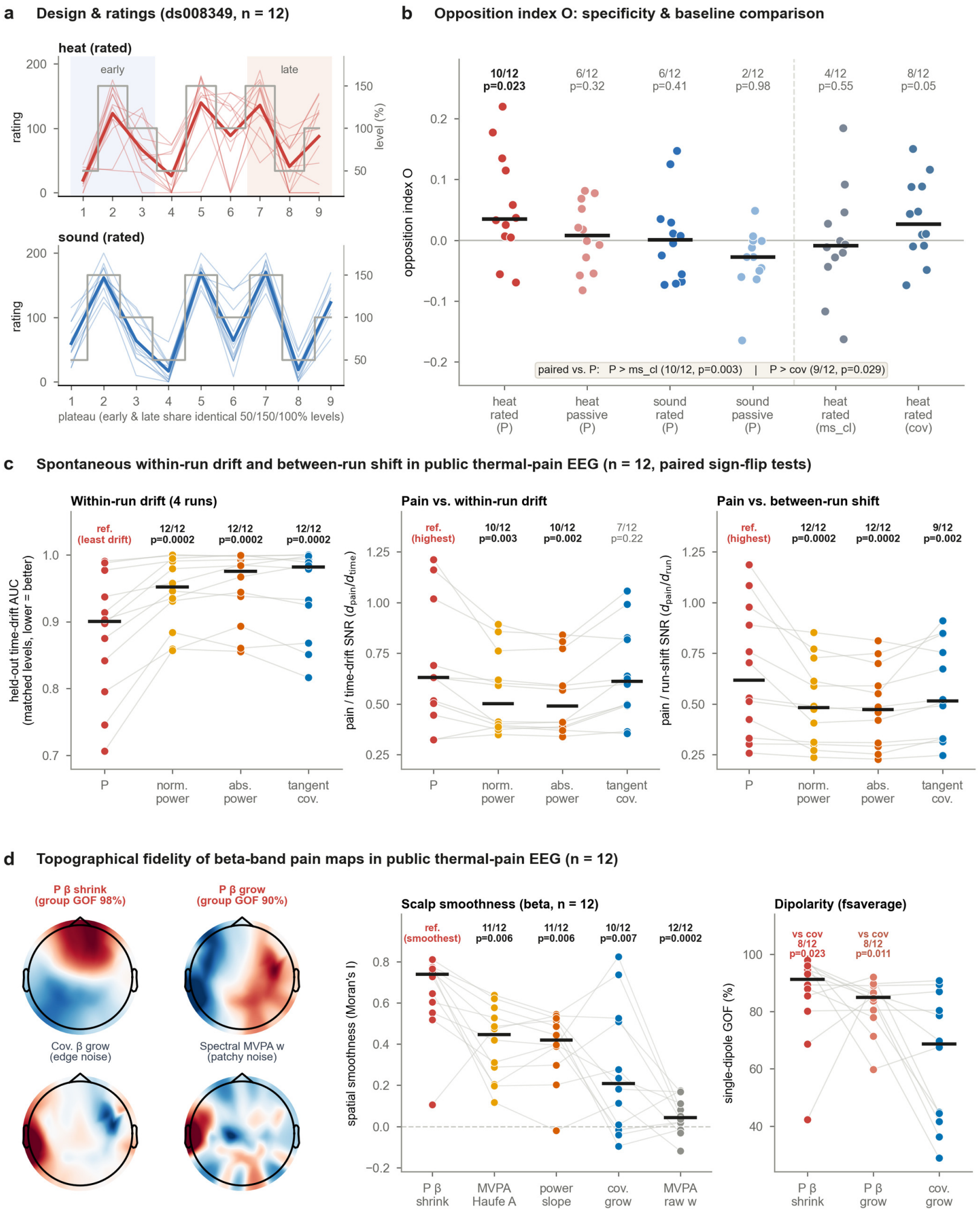
External validation on the public sustained-pain EEG dataset (OpenNeuro ds008349; Champagne et al. 2026; n = 12, difference-whitened). a Nine-plateau stimulus profile (grey steps, right axis) and individual/mean continuous ratings during thermal pain (red) and aversive sound (blue); shaded bands mark the matched-level early (plateaus 1–3) and late (plateaus 7–9) thirds used to quantify spontaneous within-run drift. b Opposition index O of P across the four recordings alongside classical hard-labelled microstates (ms_cl) and tangent covariance (cov) on rated heat (bars: medians; counts and exact one-sided sign-flip p-values above; paired comparisons against P in box below). c Spontaneous within-run drift and between-run shift across multi-electrode representations: held-out leave-one-level-out drift AUC across all four runs (left, lower is better), dimensionless pain-to-drift Mahalanobis SNR inside rated heat (centre, higher is better), and pain-to-between-run SNR comparing matched rated and passive heat runs (right, higher is better; grey lines link individual participants; exact paired sign-flip tests vs. P above). d Beta-band topographical fidelity across all 12 participants on the 43 common clean electrodes: group-level scalp maps of P shrinking (98% GOF) and growing (90% GOF) versus edge-noisy spatial covariance and patchy raw spectral MVPA weights (left); paired spatial smoothness (Moran’s I, centre); and paired potential-space single-dipole GOF on fsaverage (right). Full values appear in Supplementary Table 2.

We analysed the first 12 participants (by participant ID: sub-002 to sub-010, sub-012, sub-013, sub-015) with all four recordings complete. Signals were filtered (1–40 Hz), down-sampled to 250 Hz, and average-referenced after rejecting electrodes whose log variance deviated by > 1.0 from the median of their six nearest neighbours in any run (51–60 channels retained per participant). Non-overlapping 4-s windows were extracted within plateaus (discarding the first 8 s after each step and windows exceeding 100 *µ*V), and ocular artefacts were regressed out using the two leading principal components of frontal-pole channels (1–15 Hz), retaining 90–101 clean windows per run (≥ 6 per plateau). Feature computation matched all nine clinical families (including 5-map subject-specific classical hard-labelled microstates, graded shares, graded expression, and single-band / off-diagonal decompositions of P), replacing within-block slopes with between-plateau steps (difference between neighbouring plateau means) whitened by the Ledoit–Wolf first-difference noise covariance of consecutive 4-s windows within plateaus. To prevent negative autocorrelation by construction, O averaged minus the cosine over the 10 pairs of rising and falling steps sharing no plateau. Axis reproducibility R (cosine between rated and passive heat axes) and cross-modal transfer C (cosine between rated heat and rated sound axes) were tested across the 12 participants using exact one-sided sign-flip tests (2^12^ = 4,096 assignments, smallest attainable p = 1/4,096 = 0.0002).

The symmetric plateau design of ds008349 also embeds two spontaneous confound benchmarks directly inside the recordings (Fig. 3a, c). First, the early third of every run (plateaus 1–3: 50, 150, 100%) and the late third (plateaus 7–9: 150, 50, 100%) deliver the exact same three intensity levels, isolating pure within-run elapsed-time drift over 8 minutes. We quantified this drift using held-out leave-one-intensity-level-out shrinkage linear discriminant analysis (training on two intensity levels and testing early-vs-late discrimination on the held-out third level, averaged across all four runs) so that stimulus intensity could not leak into the time classifier. Second, the rated and passive heat runs deliver the identical nine-plateau thermal sequence in separate runs, isolating between-run baseline shift (quantified with the same held-out leave-one-level-out AUC). To place pain sensitivity and confound vulnerability on a single scale that cancels differences in feature dimensionality, we computed two dimensionless Mahalanobis signal-to-noise ratios in each family’s difference-whitened space: *d*_pain_/*d*_time_ (whitened distance between 150% and 50% plateaus divided by whitened late-vs-early distance within rated heat) and *d*_pain_/*d*_run_ (whitened 150%-vs-50% pain distance divided by whitened rated-vs-passive heat distance). Paired comparisons between P and each baseline used exact one-sided sign-flip tests across the 12 participants.

To assess topographical interpretability on the same external recordings, we also extracted each participant’s pain-related scalp map on the 43 clean electrodes shared across all 12 participants: the leading growing (*m*_+_) and shrinking (*m*_−_) eigenvectors of step-signed Δ*P* and covariance Δ*C* (in full electrode space), pain-signed electrode power slopes (absolute and spatially normalised log power), and naive single-subject spectral MVPA classifiers distinguishing 150% versus 50% heat plateaus via shrinkage linear discriminant analysis (extracting both raw classifier weights w and Haufe et al. 2014 forward activation patterns *A* = Σ*_x_w*). Spatial smoothness was quantified by Moran’s I on the symmetric 5-nearest-neighbour electrode graph (MORAN 1950); physiological dipolarity of potential-space topographies (P versus covariance) was quantified by single-dipole goodness of fit (GOF) in the fsaverage three-layer boundary-element model; and cross-subject consistency was measured by mean pairwise |r| across all 66 participant pairs.

### 2.4 Clinical validation: neurostimulation for phantom limb pain

#### 2.4.1 Patients, protocol, and EEG preprocessing

Six adult patients with chronic phantom limb pain and implanted neurostimulation electrodes were analysed (Table 2); one participant from this cohort also participated in a previously reported prosthetic-control study (Knyshenko et al. 2025). Group membership was determined strictly from clinical session protocols recorded independently of the EEG, with anonymised participant codes denoting clinical responders (R1–R3) and clinical controls (C1–C3): three clinical responders (R1, R2, R3) whose phantom pain reliably intensified after switching stimulation off and subsided after switching stimulation on, and three clinical controls: one intermediate responder (C1: pain returned after switching off, whereas shooting sensations and burning persisted without clear suppression when switched on), one patient who perceived stimulation paresthesia without reliable pain relief (C2: pain did not track stimulation, easing after switching off and fluctuating or increasing when switched on), and one patient with suboptimal lead coverage and no analgesic relief during the recorded session (C3). Five patients had upper-limb amputations with peripheral nerve stimulation (PNS) leads implanted at the median nerve (R1: left-sided amputation at the elbow level; R2: right-sided amputation at the shoulder level; R3: bilateral transcarpal amputations, with the lead implanted on the left; C1: bilateral amputations of the distal third of the forearms, with the lead implanted on the right; C2: bilateral amputations at the elbow level, with the lead implanted on the left). Across these five patients, therapeutic stimulation spanned current-controlled and voltage-controlled settings across multiple devices (Boston Scientific in R2 and R3; St. Jude Medical in C2). Operationally, the clinical team defined sham as a blinded non-therapeutic control setting chosen per device and patient rather than a single standardised waveform: all three clinical responders received active non-therapeutic current during sham (alternative contact pairs at matched amplitude in R1, reduced amplitude and altered frequency in R2, and sub-therapeutic 10.2% amplitude in R3), whereas reduced voltage (C1) or zero-amplitude sham under identical blinded switching (C2; and C3 below) occurred only in clinical controls (Table 2). The sixth patient (C3) had a right-sided lower-limb amputation at the level of the distal third of the leg, with dorsal root ganglion (DRG; Rishena) leads at L5 (proximal adapter slot 0–7) and S1 (distal slot 8–15). During the EEG recording, stimulation delivered 4.2 mA, 350 *µ*s, 60 Hz exclusively through two bipolar pairs on the upper L5 lead (contacts 4+/5− and 6+/7−), leaving the lower S1 lead inactive, whereas sham delivered 0 mA (200 *µ*s, 60 Hz). Although C3 felt current propagating down the leg during active stimulation, the patient reported that stimulation did not reach the painful stump region and pain stayed constant (≈7–8/10) across OFF, Sham, and ON blocks; clinical notes documented suboptimal lead coverage requiring an additional electrode (subsequently programmed on a Boston Scientific system at 1.2 mA, 180 *µ*s, 90 Hz). The study was approved by the Ethical Committee of the Far East Federal University Biomedicine School (Protocol No. 4; April 16, 2021; registered at ClinicalTrials.gov as NCT05650931) and by the Ethical Committee of the Federal Center of Brain Research and Neurotechnologies of the Federal Medical and Biological Agency (Protocol No. 02/16-09-24; September 16, 2024), and was conducted in accordance with the Declaration of Helsinki. All patients provided written informed consent prior to participation.

**Table 2.** Clinical profile, session order, stimulation parameters, and gradual block durations for the six patients (R1–R3: clinical responders; C1–C3: clinical controls).

| **Patient** | **Clinical group** | **Session order** | **Limb & implanted target** | **Stimulation parameters (Clinical / Sham)** | **Gradual blocks: OFF / ON / Sham (min)** |
|---|---|---|---|---|---|
| R1 | Responder | A | Left upper limb (elbow level); left median nerve (PNS) | Clin: 0.5 mA, 210 *µ*s, 80 Hz (12+/15−); Sham: 0.5 mA, 210 *µ*s, 80 Hz (8+/16−) | 34 / 34 / 13 |
| R2 | Responder | A | Right upper limb (shoulder level); right median nerve (PNS, Boston Sci.) | Clin: 4.5 mA, 40 Hz; Sham: 0.7 mA, 80 Hz | 23 / 35 / 13 |
| R3 | Responder | B | Bilateral upper limbs (transcarpal); left median nerve (PNS, Boston Sci.) | Clin: 2.6 mA, 180 *µ*s, 80 Hz (3 cathodes / 1 anode); Sham: 10.2% amp. | 28 / 20 / 10 |
| C1 | Control (intermediate) | B | Bilateral upper limbs (distal third of forearms); right median nerve (PNS) | Clin: 0.15 V, 90 *µ*s, 80 Hz (4−/2+, 10−/7+); Sham: 0.10 V, 90 *µ*s, 80 Hz | 28 / 25 / 8 |
| C2 | Control (stim., no relief) | A | Bilateral upper limbs (elbow level); left median nerve (PNS, St. Jude) | Clin: 7.6 mA, 500 *µ*s, 100 Hz (7−/8+); Sham: 0 mA | 30 / 26 / 11 |
| C3 | Control (suboptimal lead, no relief) | B | Right lower limb (distal third of leg); L5/S1 DRG (Rishena; L5 active only) | Clin: 4.2 mA, 350 *µ*s, 60 Hz (L5: 4+/5−, 6+/7−; S1 inactive); Sham: 0 mA, 200 *µ*s, 60 Hz | 23 / 8 / 9 |

Each patient completed a single 64-channel EEG session (NVX136 amplifier, Medical Computer Systems, Moscow, Russia; extended 10–10 montage; C1 recorded at 128 channels and subsampled to the same 64 channels; sampled at 1,000 Hz in R1, R2, C2 and 500 Hz in R3, C1, C3; online passband 0.5–70 Hz, or 0.05–70 Hz in 500-Hz recordings). Sessions alternated four static resting anchors (three 2-min eyes-open and three 2-min eyes-closed segments each) with three continuous eyes-open gradual blocks initiated by switching the stimulator during the first minute (Fig. 4a). The resting anchors comprised three constant-stimulation conditions: StimON (recorded twice, with therapeutic neurostimulation switched on), StimOFF (with stimulation switched off after pain return), and Sham (under sham stimulation). Correspondingly, the three gradual transition blocks tracked EEG evolution immediately after switching stimulation off (OFF block), switching stimulation back on (ON block), and switching to sham stimulation (Sham block). In Order A (R1, R2, C2: StimON – block OFF – StimOFF – block ON – StimON – block Sham – Sham), the Sham block followed effective stimulation, providing two pain-return blocks (OFF, Sham) and one suppression block (ON). In Order B (R3, C1, C3: StimON – block OFF – StimOFF – block Sham – Sham – block ON – StimON), the Sham block followed StimOFF without an expected pain reversal and was therefore excluded from the primary index (contributing to noise covariance and evaluated separately as a design check).

**Fig. 4.**
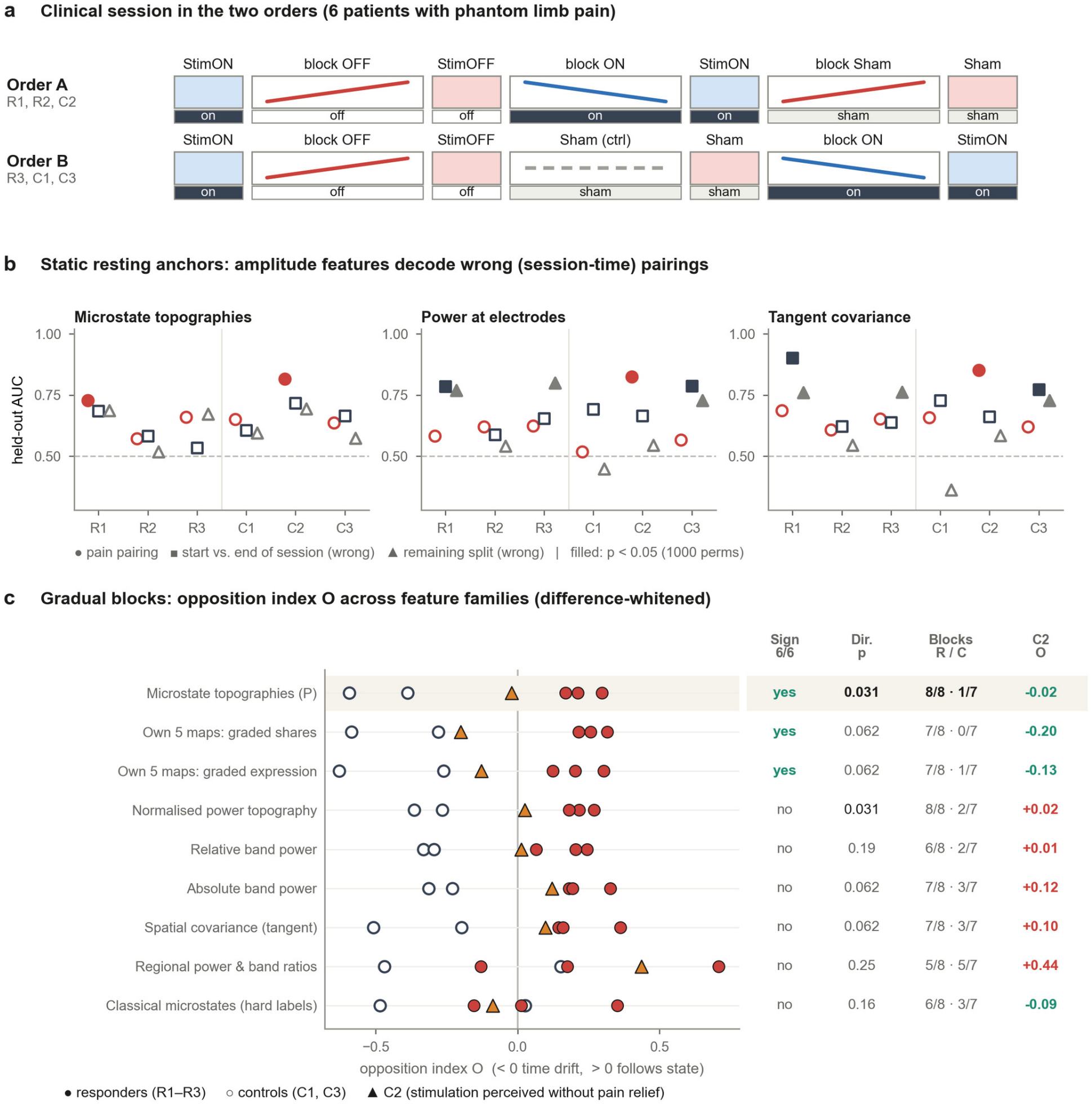
Clinical validation in six patients with phantom limb pain. a Session protocols in Order A (R1, R2, C2) and Order B (R3, C1, C3), showing constant resting anchors (shaded boxes) and gradual blocks with expected pain trajectories. b Static resting-anchor decoding (held-out AUC) for the pain pairing (red circles) versus the two wrong session-time pairings (squares, triangles; filled symbols indicate p < 0.05, 1,000 permutations). Power and covariance decode wrong pairings in 5/12 cases each, versus 0/12 for microstate topographies (P). c Difference-whitened opposition index O across all nine feature families on the gradual blocks (filled red circles: responders R1–R3; hollow circles: controls C1, C3; amber triangle: C2, stimulation perceived without pain relief), with right-hand columns summarising 6/6 sign separation, exact direction p, held-out block hits (responders/8 · controls/7), and C2’s O. Full numerical values appear in Supplementary Tables 3 and 4.

Data were down-sampled to 250 Hz and average-referenced. A single 30-component independent component analysis (3–30 Hz) was computed across all recordings of each patient; artefactual components were rejected manually. Residual transient artefactual segments (1.0–2.8% of recording duration across patients) were also marked manually and excluded prior to windowing. Signals were band-pass filtered into theta (4–8 Hz), alpha (8–13 Hz), and beta (13–30 Hz) with zero-phase FIR filters, excluding 1 s around every segment splice.

#### 2.4.2 Main comparison, resting anchors, ablation, and robustness checks

On the gradual blocks, all nine feature families were evaluated using difference-whitened O, plain difference-standardised O, exact group contrast, exact direction test, and held-out block projections. To dissect the representation, we ran the P-matrix ablation (*P*_full_, *P*_offdiag_, *P*_diag_) and swept template counts K = 4, 5, 6, 7, 8 for graded shares, graded expression, and classical hard labels. Robustness of P was verified across subspace dimensionality (d = 3–6), single frequency bands, discarding the first 1, 2, or 3 min of every block (ruling out acute stimulator-switching artefacts), and including Order B Sham as an additional return block. On the static resting anchors, each feature family was evaluated with shrinkage linear discriminant analysis (projecting out the difference between the two recordings within each pole) holding out one 2-min segment per recording in turn. Four anchors admit three balanced 2-vs-2 pairings: the true pain pairing (StimOFF + Sham vs. two StimON recordings) and two wrong pairings (start vs. end of session, and the remaining split) that carry no pain information and quantify session-time confounding. Significance was assessed via 1,000 random segment-to-recording reassignments; decoding eyes-closed versus eyes-open segments on held-out anchors served as a positive control.

#### 2.4.3 Shared beta topography, cross-patient transfer, and source localisation

To inspect the spatial patterns underlying any single-band separation observed in the gradual-block analysis (see Results), we averaged the within-block linear slope matrices of P in each band across a patient’s informative blocks with the suppression block sign-reversed. The leading positive eigenvector *m*_+_ and most negative eigenvector *m*_−_ of this pain-signed Δ*P* matrix represent the unit-norm topographies whose share of GFP-peak energy grows most and shrinks most as pain returns; their eigenvalues express the change in percentage points (pp) per block. Focusing on the carrying frequency band identified in the robustness analysis (beta, 13–30 Hz; see Results), we tested whether these topographies converged across the three independent responders by computing the mean pairwise absolute spatial correlation |r| across the three pairs (R1–R2, R1–R3, R2–R3). Exact chance similarity was computed by drawing 10,000 random unit vectors uniformly inside each responder’s own beta principal-topography subspace, accounting for patient-specific subspace dimensionality (d = 3 or 6).

To test out-of-patient generalisation without fitting any parameters on the test patient, we performed leave-one-responder-out (LORO) beta template transfer. For each held-out responder, the polarity-aligned growing maps *m*_+_ and shrinking maps *m*_−_ of the other two responders were averaged and re-normalised to form a fixed pair of template maps (*m̄*_+_, *m̄*_−_); for each of the three control patients, all three responders formed the template. Every 20-s beta matrix *P_t_* of the held-out patient was then projected onto the single untrained scalar readout

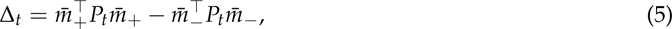

multiplied by 100 to express percentage points of GFP-peak energy. For each patient, we computed the linear slope of Δ*_t_* over each informative block, signed by the expected pain direction (return +1, suppression −1), and evaluated group separation across all 20 partitions.

Source generators of each responder’s beta growing and shrinking topographies were estimated by fitting single equivalent current dipoles (Gramfort et al. 2013) in the three-layer fsaverage boundary-element head model (standard 64-electrode positions, average reference), reporting MNI coordinates, goodness of fit (GOF), nearest Desikan–Killiany cortical label (Desikan et al. 2006), and PALS-B12 Brodmann area relative to the precentral hand knob (Yousry et al. 1997). As a secondary check against the literature, the same beta maps were correlated with canonical resting-state templates from Koenig et al. (2002), Koenig et al. (2024), and Custo et al. (2017) interpolated via spherical splines (Perrin et al. 1989) via MICROSTATELAB (Nagabhushan Kalburgi et al. 2024), tested against 10,000 random draws from each patient’s beta subspace. To inspect whether conventional spectral summaries reveal state structure visually, we computed resting-anchor power spectral densities (3–30 Hz, relative to each patient’s mean resting spectrum in dB), block-normalised time-frequency spectrograms during OFF and ON gradual blocks, and difference-whitened electrode band-power leave-one-block-out slopes.

#### 2.4.4 Secondary interpretability comparison: naive spectral MVPA on clinical recordings

In applied EEG research, single-patient neurostimulation states are often explored via multivariate pattern analysis (MVPA) on electrode band power, interpreting either classifier weights or forward activation patterns as spatial biomarkers. As a secondary interpretability check on the six clinical PLP patients, we recomputed single-patient spectral MVPA from scratch on 64-electrode beta log power using shrinkage linear discriminant analysis (and verified consistency with L2-regularised logistic regression) in two standard setups: (1) static resting anchors (StimOFF + Sham vs. StimON) and (2) gradual blocks (pain-return vs. suppression blocks, plus late-half splits). For each classifier, we extracted both raw discriminant weights w and Haufe et al. (2014) forward activation patterns *A* = Σ*_x_w*, alongside gradual beta log-power slopes and beta spatial-covariance change eigenvectors. Every resulting beta scalp map was evaluated identically to P on inter-responder spatial convergence (mean pairwise |r| and signed r across R1, R2, and R3), spatial smoothness (Moran’s I on the 64-electrode 5-nearest-neighbour graph; MORAN 1950), similarity to control patient C2 (who felt stimulation without pain relief), overlap with the wrong session-time pairing on resting anchors, single-dipole GOF (for potential-space maps), and untrained LORO cross-patient transfer on gradual blocks.

## 3 Results

### 3.1 Simulation benchmark

We first tested whether the difference-whitened opposition index O and exact randomisation tests are properly calibrated, how they behave across linear and nonlinear state trajectories, and under what exact conditions amplitude-free microstate topographies (P) outperform spectral and covariance baselines (Fig. 2; Supplementary Table 1).

Across null simulations, both exact statistical tests maintained tight nominal false-positive control for every feature family. When blocks fluctuated independently with no systematic trend (20,000 simulated six-subject studies), complete 3-vs-3 group separation occurred at the expected 5% rate across all six representations (4.8–5.3%; P: 5.25%), and exact responder direction confirmation remained at or below its nominal 1.56% floor (1.0–1.3%; P: 1.12%). Adding random monotonic time-on-task drifts left group separation calibrated (4.7–5.1%; P: 4.92%) while suppressing false direction hits nearly to zero (≤ 0.15%), because monotonic drift pulls O negative.

When a genuine neural state shifted topographical composition in the absence of an amplitude confound, all feature families detected the opposite block courses comparably, and difference-based whitening preserved strong sensitivity even on sharply curved, saturating trajectories (Fig. 2b). Under a linear state exchange (*δ* = 0.3), P (median O = +0.54), normalised power topography (+0.49), log electrode power (+0.48), and tangent covariance (+0.53) achieved closely matched positive indices (with oracle five-map graded expression at +0.65 and hard labels at +0.73). When the same endpoint change unfolded along a rapidly saturating curve (1 − *e*^−^*^u^*^/0.25^), where residual-based whitening would inflate noise along the signal axis, difference-whitened P retained robust positive opposition (median +0.42, IQR [+0.28, +0.55]), edging out both log power (+0.38) and tangent covariance (+0.41).

The feature families diverged sharply once global oscillatory amplitude varied with the intervention or with elapsed time (Fig. 2b–d). When stimulation shifted global amplitude without altering cortical state (g = 0.2, *δ* = 0), amplitude-free P and normalised power topography remained centred at zero (median O = 0.00 and −0.01; false direction hits 1.55% and 1.93%, matching the 1.56% nominal rate), whereas log power and tangent covariance mistook stimulation gain for a state shift (median O = +0.35 and +0.38), triggering false direction confirmations in 67.8% and 72.1% of studies. Conversely, when monotonic time drift shifted global amplitude alongside a true state change (*δ* = 0.3, k = 0.4), P and normalised power topography stayed strongly positive (+0.53 and +0.50), while log power and covariance flipped sign to negative (−0.33 and −0.35). Across the stimulation-gain sweep at *δ* = 0.3 (Fig. 2c), P and normalised power topography maintained high group separation throughout (78.9–86.6% and 80.4–87.6% from g = 0 to g = 0.4), whereas log power and covariance collapsed sharply (from 82.7% to 20.0% and from 82.3% to 20.3%). Across the effect-size sweep at g = 0.2 (Fig. 2d), P reached 80% separation at roughly two-thirds the state strength required by amplitude-bearing baselines (*δ* ≈ 0.30 vs. ≈ 0.45).

Evaluating how accurately each representation recovered the true generative cortical sources revealed a topographical advantage of P even when decoding accuracy was identical (Fig. 2e; Supplementary Table 1). Even in the zero-gain regime (g = 0, where P, power, and covariance decode opposite courses comparably at ≈ 82%), Δ*P* achieved higher and tighter joint pair recovery (minimum |r| across both sources) than spatial covariance on both the dominant S1/S2 pair (0.812, IQR [0.732, 0.841] vs. 0.713 [0.563, 0.797]; individual sources 0.877 / 0.839 vs. 0.885 / 0.816) and the non-dominant S3/S4 pair (0.963 [0.946, 0.972] vs. 0.883 [0.656, 0.958]; individual sources 0.977 / 0.972 vs. 0.964 / 0.933). By contrast, because squaring amplitudes discards dipolar polarity and mixes overlapping fields, electrode log power correlated poorly with the generative scalp potentials at g = 0 (0.256 on S1/S2, 0.070 on S3/S4; and only 0.640–0.774 against the squared difference) before saturating uniformly positive across the whole scalp under gain (Fig. 2e). Once stimulation gain entered (g = ±0.2), P remained completely invariant across both pairs (joint minimum 0.812 on S1/S2 and 0.963 on S3/S4), whereas spatial covariance collapsed through a resting-mode lock-in mechanism: because Δ*C* ≈ 2*g C*_rest_ + Δ*C*_state_, its leading eigenvector latched onto the dominant resting covariance mode (rest PC1, |r| = 0.978–0.979). On S1/S2 at g = +0.2, this lock-in produced a spurious 0.983 match to S1 solely because S1 dominates baseline power (spatial covariance yielded almost the same match to S1, 0.950, and 0.996 with rest PC1, even in the zero-state gain control *δ* = 0, g = +0.2), while collapsing on S2 (0.328), reversing onto S1 under negative gain g = −0.2 (0.326), and failing both sources on the non-dominant S3/S4 pair (growing 0.543, shrinking 0.477, joint minimum 0.414).

### 3.2 Validation on public sustained-pain EEG

We next validated the framework on the independent public sustained-pain dataset (OpenNeuro ds008349, Champagne et al. 2026; n = 12; Fig. 3; Supplementary Table 2). Because alternating 44–64 s heat plateaus involve no electrical stimulation artefact, these recordings test whether P tracks rated thermal pain selectively, outperforms classical hard-labelled microstates, suppresses spontaneous within-session drift and between-run shifts, and yields cleaner cortical scalp maps than spectral and covariance baselines.

Microstate topographies (P) tracked continuously rated thermal pain specifically, without responding to passive heat or aversive sound (Fig. 3b). During rated thermal pain, P was positive in almost every participant (10/12, median O = +0.035, exact sign-flip p = 0.023; plain difference-standardisation: 10/12, +0.029, p = 0.030). By contrast, passive thermal stimulation without rating (6/12, +0.008, p = 0.32), rated aversive sound (6/12, +0.001, p = 0.41), and passive sound (2/12, −0.027, p = 0.98) showed no consistent opposition. Within individuals, the thermal axis aligned positively between rated and passive heat in most participants (8/12, median R = +0.113, p = 0.089) while showing no overlap with rated sound (5/12, median C = −0.029, p = 0.62).

Comparing all nine feature families on the same rated thermal-pain windows separated the microstate variants while confirming the zero-gain simulation regime (Fig. 3b; Supplementary Table 2, Part A). Classical hard-labelled microstates failed completely (4/12, median −0.009, p = 0.55), losing to P in paired within-subject comparisons (10/12, p = 0.0027). Exploratory five-map graded shares (8/12, +0.023, p = 0.11) and graded expression (8/12, +0.042, p = 0.068) also missed significance, and tangent covariance reached only borderline significance (8/12, +0.027, p = 0.050; paired P > cov in 9/12, p = 0.029). Consistent with the absence of an electrical gain confound, spectral power baselines tracked the rapid 50-s heat steps robustly via acute event-related desynchronisation (normalised power topography: 10/12, p = 0.0027; regional ratios: 10/12, p = 0.0015; absolute power: 9/12, p = 0.0039; relative power: 9/12, p = 0.0085).

Even on these short 8-min healthy-volunteer runs, however, P held two clear empirical advantages over electrode power and covariance: markedly lower vulnerability to spontaneous drift and higher scalp topographical fidelity (Fig. 3c–d; Supplementary Table 2, Parts B–C). First, contrasting matched-level late versus early thirds of each run via leave-one-level-out cross-validation showed lower within-run drift AUC for P than for normalised power topography, absolute power, and tangent covariance in every single participant (median 0.900 vs. 0.952, 0.975, and 0.982; 12/12, p = 0.0002, the exact 1/4,096 floor for all three). Between-run shift AUC distinguishing identical rated and passive heat sequences was likewise lower for P (0.978 vs. 1.000, 1.000, and 0.999; 9/12, p = 0.0020; and 8/12, p = 0.012 vs. relative power 0.986). Expressing pain contrast relative to confound shift as dimensionless Mahalanobis ratios (cancelling feature dimensionality) confirmed superior signal-to-confound separation for P both against within-run drift (*d*_pain_/*d*_time_ = 0.63 vs. 0.49 for absolute power, 10/12, p = 0.0017, and 0.50 for normalised power, 10/12, p = 0.0032) and against between-run shift (*d*_pain_/*d*_run_ = 0.62 vs. 0.47, 0.48, and 0.52 for absolute power, normalised power, and covariance; 12/12, p = 0.0002; 12/12, p = 0.0002; and 9/12, p = 0.0024).

Second, inspecting the pain-related scalp topographies on the 43 clean electrodes shared across participants showed substantially smoother, more dipolar cortical maps for P than for spectral or covariance methods (Fig. 3d; Supplementary Table 2, Part C). In the beta band, the pain-shrinking and pain-growing eigenvectors of Δ*P* formed coherent midline frontocentral and oblique dipolar fields (group single-dipole GOF 98.4% and 90.1%), yielding markedly higher individual spatial smoothness (Moran’s I median +0.738 for *P*_shrink_) than spatial covariance (+0.208; 10/12, p = 0.0066), electrode power slopes (+0.420; 11/12, p = 0.0059), naive spectral MVPA Haufe forward patterns (+0.446; 11/12, p = 0.0056), and raw MVPA weights (+0.043; 12/12, p = 0.0002). The same smoothness advantage replicated in alpha (*P*_grow_ median +0.647 vs. +0.398 for covariance, 10/12, p = 0.0022, and −0.048 to +0.332 for all spectral and MVPA maps, 12/12, p = 0.0002). In potential space on fsaverage, single-dipole GOF was significantly higher for P than for spatial covariance (growing eigenvector) in both beta (91.2% shrinking and 85.0% growing vs. 68.7%; 8/12, p = 0.023 and p = 0.011) and alpha (90.7% and 86.8% vs. 64.7%; 9/12, p = 0.010 and p = 0.0037), mirroring our simulation finding that amplitude suppression causes covariance to accumulate temporal and frontal edge noise. Cross-subject spatial consistency (mean pairwise |r|) was likewise highest for P across all three bands (0.394 theta, 0.405 alpha, 0.383 beta vs. 0.125–0.310 for spectral and MVPA maps).

### 3.3 Clinical validation in phantom limb pain

We then applied the framework to the six patients receiving implanted neurostimulation for phantom limb pain (Fig. 4a; Table 2). Critically, for every patient, the resting principal-topography basis used to construct P was estimated exclusively from the static resting anchors and never saw any gradual-block data, ensuring strict out-of-block evaluation without circularity.

Decoding the static resting anchors demonstrated first why comparing separated resting snapshots fails within a single clinical session (Fig. 4b; Supplementary Table 4, Part A). Every feature family decoded the eyes-closed versus eyes-open positive control reliably on held-out anchors (AUC 0.94–1.00 for P, 0.96– 1.00 for power and covariance, 0.82–1.00 for classical microstates), ruling out basic data-quality failures. On the true pain pairing, however, no family separated responders from controls (P reached p < 0.05 in responder R1, AUC 0.73, p = 0.030, and control C2, AUC 0.82, p = 0.012; absolute power and covariance reached significance only in C2, AUC 0.83 and 0.85, p ≤ 0.006). Furthermore, amplitude-bearing families systematically decoded the wrong (session-time and remaining) pairings that carry no pain information: relative power produced 6/12 false positives (p < 0.05), absolute power and tangent covariance produced 5/12 each (reaching AUC 0.90 in R1), normalised power topography produced 3/12, and regional ratios and classical microstates produced 2/12 each, whereas P produced 0/12 false positives on wrong pairings. Static resting contrasts in single clinical sessions are thus dominated by elapsed session time for spectral features and by stimulation perception (C2) rather than analgesia.

Moving to the gradual opposite-course blocks resolved this session-time confound and clearly separated the feature families (Fig. 4c; Supplementary Table 3, Part A). Difference-whitened microstate topographies (P) were the only representation to pass every clinical criterion simultaneously: every responder scored positive while every control scored negative (O = +0.17, +0.21, +0.30 for R1, R2, R3 vs. −0.39, −0.02, −0.59 for C1, C2, C3), achieving complete group separation (exact p = 0.05), full 6/6 sign separation, exact confirmation of the predicted block directions in responders (p = 0.031, the smallest attainable value), and 8/8 held-out responder blocks moving in the predicted direction versus 1/7 control blocks. Plain difference-standardisation without whitening preserved both complete group separation (p = 0.05) and exact direction confirmation (p = 0.031). In particular, P rejected both forms of non-analgesic active stimulation: median-nerve paresthesia without pain tracking (C2, O = −0.02) and high-amplitude L5 DRG stimulation (4.2 mA, 350 *µ*s, 60 Hz) that evoked leg paresthesia without reaching the painful stump region due to suboptimal lead coverage (C3, O = −0.59).

Comparing the exploratory five-map microstate variants showed why removing hard clustering is necessary. Both graded map shares (+0.22, +0.26, +0.32 vs. −0.28, −0.20, −0.58) and graded map expression (+0.12, +0.20, +0.30 vs. −0.26, −0.13, −0.63) achieved complete group separation (p = 0.05) and 6/6 sign separation (7/8 responder blocks, direction p = 0.062). By contrast, classical hard-labelled microstate parameters computed from the exact same five resting maps failed completely (O = −0.15, +0.35, +0.01 vs. +0.03, −0.09, −0.48; group p = 0.25, direction p = 0.16).

Control patient C2, who perceived stimulation paresthesia without experiencing pain relief, provided a direct empirical confirmation of our stimulation-gain simulation (amber triangles in Fig. 4c). Every amplitude-bearing baseline yielded a positive opposition index in C2, misclassifying stimulation sensation as an analgesic trajectory: absolute band power (O = +0.12, plain +0.71; direction p = 0.062), tangent covariance (+0.10, plain +0.38; direction p = 0.062), regional ratios (+0.44; failing group p = 0.30 and direction p = 0.25), and relative power (+0.01; direction p = 0.19). Stripping global band power via normalised power topography brought C2 close to zero (+0.02, whitened group p = 0.05, direction p = 0.031), yet still missed sign separation in C2, lost group separation without whitening (p = 0.15), and suffered 3/12 wrong-pairing false positives at rest. Only amplitude-free microstate topographies excluded C2 across both gradual blocks and resting anchors.

Inspecting the raw spectral dynamics of the same six sessions illustrates visually why conventional band power fails to track clinical analgesia (Fig. 5). Across all six patients, resting-anchor power spectra overlapped closely between StimON and StimOFF across theta, alpha, and beta bands, whereas Sham showed mainly a uniform broadband offset driven by session order (Fig. 5a). During the 8–35 min gradual blocks, block-normalised time-frequency spectrograms were dominated by sporadic broadband amplitude bursts and slow drifts with no systematic opposite-course evolution between OFF and ON blocks (Fig. 5b). Even after multivariate difference-whitening across all 64 electrodes and three bands, linear leave-one-block-out slopes showed an almost flat Sham block in responder R1 alongside a pronounced false analgesic divergence in control C2 (O = +0.12, with red OFF and Sham lines rising and blue ON falling just like a responder; Fig. 5c).

**Fig. 5.**
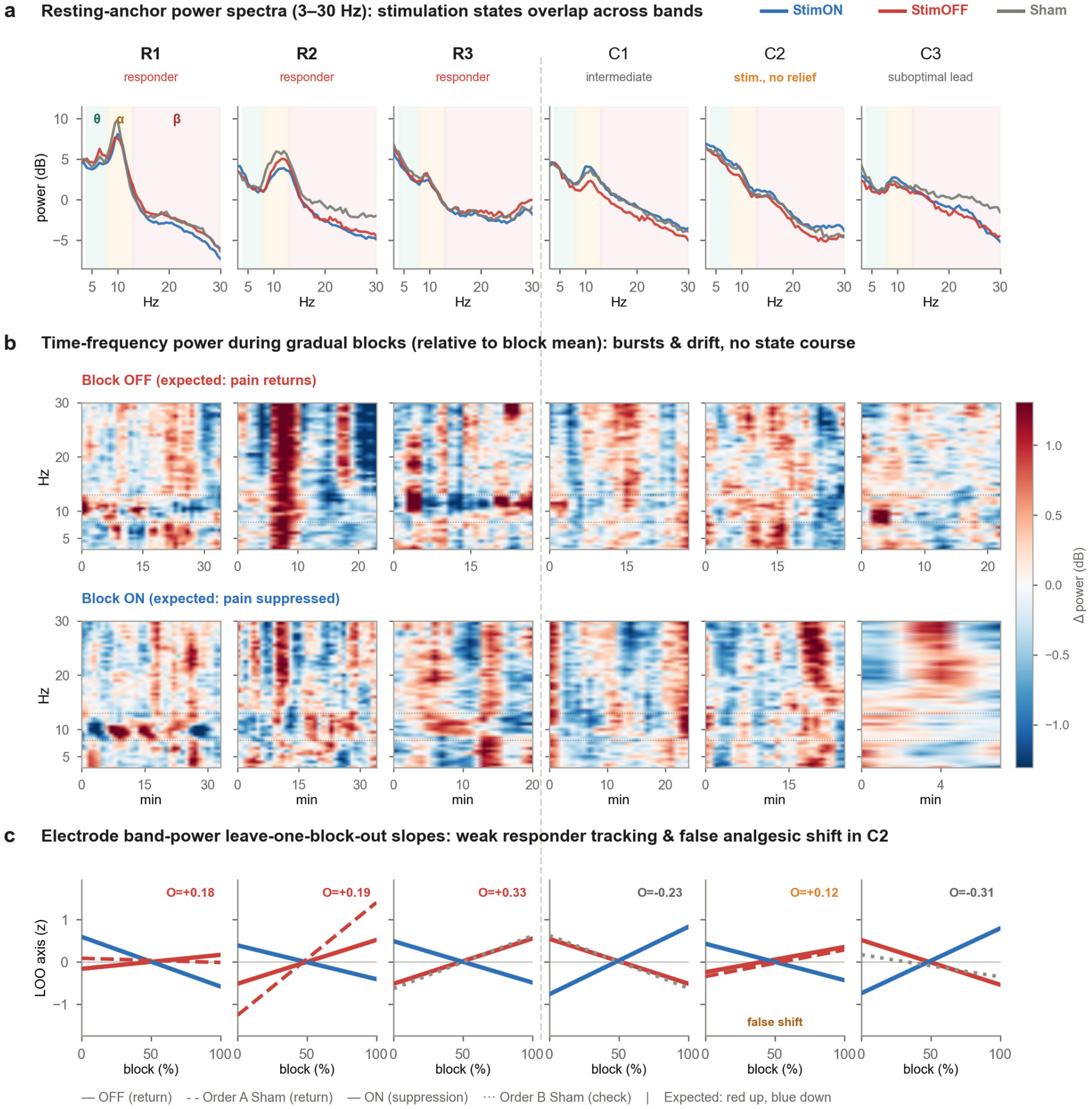
Spectral power fails to track clinical analgesic states in phantom limb pain (n = 6). a Resting-anchor power spectral densities (3–30 Hz, relative to each patient’s resting mean; vertical shading marks theta, alpha, and beta bands): StimON (blue) and StimOFF (red) curves largely overlap, while Sham (grey) reflects mainly session-time offset. b Smoothly interpolated time-frequency power spectrograms (relative to each block mean, dB) during gradual OFF (top) and ON (bottom) blocks, dominated by episodic broadband bursts and slow drifts without opposite analgesic courses. c Difference-whitened electrode band-power linear leave-one-block-out slopes across all six patients (colours and line styles match Fig. 7a), showing weak tracking in R1 alongside a false analgesic divergence in control C2 (amber shading, O = +0.12).

### 3.4 Matrix ablation and cluster-count sensitivity

Because exploratory graded shares on five resting maps also separated the clinical groups, we next asked what the full cluster-free matrix P contributes beyond fixed-template projections. Ablating P into diagonal versus off-diagonal entries and sweeping template counts across K = 4–8 revealed a consistent geometric mechanism across all three datasets (Fig. 6; Supplementary Table 4, Part B).

**Fig. 6.**
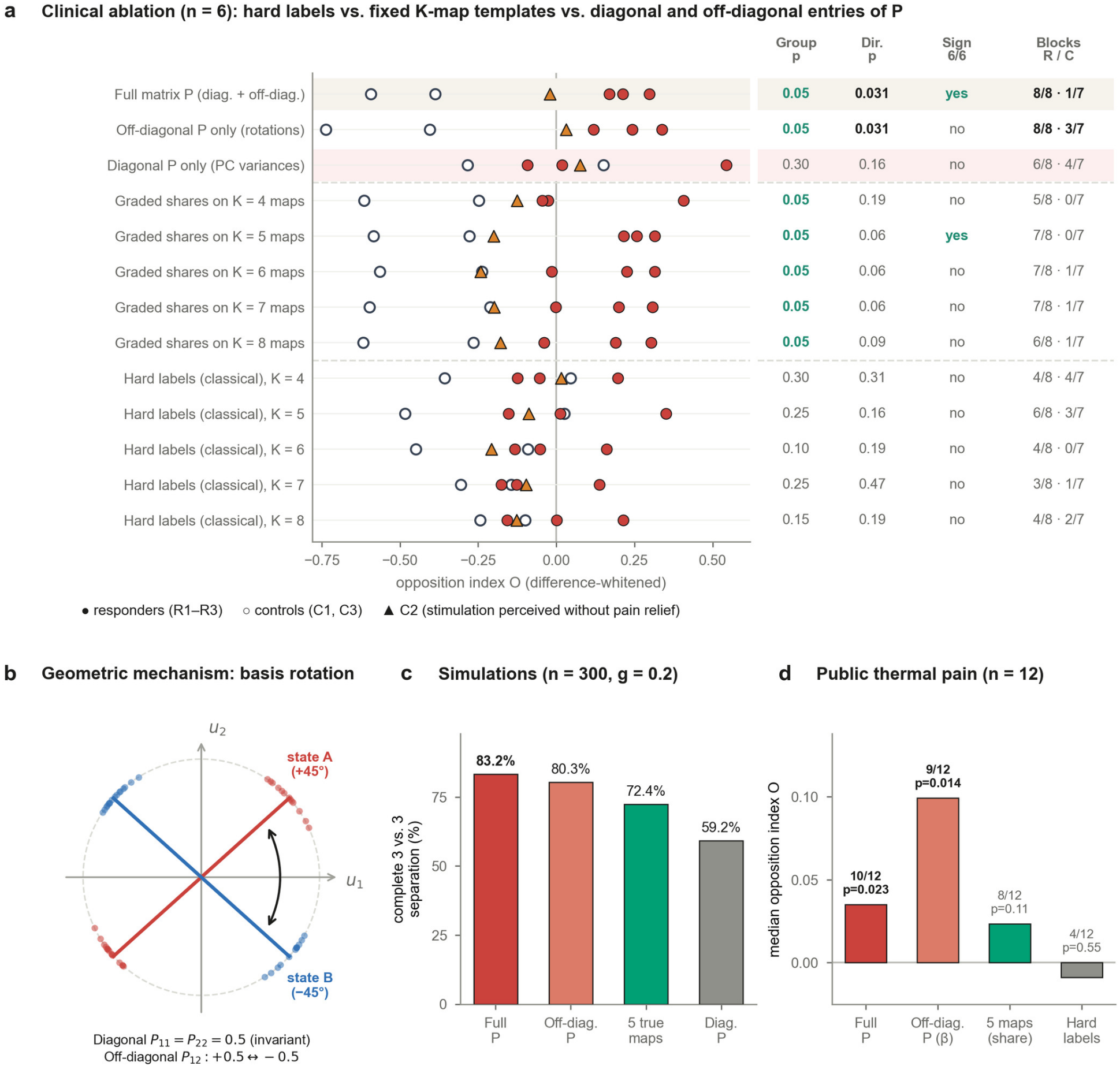
Dissecting why the full second-moment matrix P works across datasets. a Clinical PLP ablation (n = 6, difference-whitened) comparing full P, strictly off-diagonal P (topography rotations), diagonal P (resting principal-axis variances), graded shares on K = 4–8 k-means maps, and classical hard labels on K = 4–8 maps (markers as in Fig. 4c; right columns list exact group p, exact direction p, 6/6 sign separation, and held-out block hits). b Geometric mechanism in a two-axis resting subspace (*u*_1_, *u*_2_): rotating scalp topographies between +45^◦^ and −45^◦^ leaves diagonal variances *P*_11_ = *P*_22_ = 0.5 invariant while reversing the off-diagonal entry *P*_12_ from +0.5 to −0.5. c Matched simulation ablation (n = 300, *δ* = 0.3, g = 0.2): complete 3-vs-3 study separation for full P, off-diagonal P, graded expression on the five oracle source maps, and diagonal P. d Replication on the public sustained-pain dataset (ds008349, n = 12): median O, counts, and exact sign-flip p-values for full P, beta off-diagonal P, 5-map graded shares, and hard labels. Full numerical values appear in Supplementary Table 4, Part B.

In the clinical cohort, fixed-K template metrics proved brittle to the arbitrary choice of cluster count (Fig. 6a). Among K = 4, 5, 6, 7, and 8, only K = 5 preserved 6/6 sign separation: at every other cluster count, responder R1 turned negative for both graded shares (O = −0.026, −0.015, −0.001, −0.039) and graded expression (−0.031, −0.018, −0.006, −0.034), and at K = 4 responder R2 turned negative as well (−0.045 and −0.105). Across all five values of K, template projections never reached the exact direction-test floor (p = 0.062–0.219) and never predicted all eight responder blocks (5/8 to 7/8, missing R1’s Sham block), while classical hard labels failed at every K (group p = 0.10–0.30, direction p = 0.16–0.47, 3/8 to 6/8 responder blocks).

Splitting P into diagonal and strictly off-diagonal parts identified the geometric source of this advantage (Fig. 6a–b). Retaining only diagonal entries (*P*_diag_, measuring variance along fixed resting principal axes *u_j_*) caused clinical separation to collapse completely (group p = 0.30, direction p = 0.16, 6/8 responder and 4/7 control blocks; O = −0.09, +0.02, +0.54 vs. −0.28, +0.08, +0.15). Conversely, retaining only strictly off-diagonal entries (*P*_offdiag_) immediately restored complete group separation (p = 0.05), exact direction confirmation (p = 0.031, both whitened and plain), and all 8/8 held-out responder blocks (+0.24, +0.34, +0.12 vs. −0.40, +0.03, −0.74), with only C2 edging slightly above zero (+0.03) until diagonal and off-diagonal terms were combined in full P (−0.02, 1/7 control blocks). Geometrically (Fig. 6b), when a neural transition rotates scalp topographies smoothly between two resting axes *u*_1_ and *u*_2_ (e.g., from +45^◦^ to −45^◦^), projections onto the resting axes stay constant (*P*_11_ = *P*_22_ = 0.5), hiding the shift from *P*_diag_ and making fixed k-means templates depend sensitively on centroid placement. The off-diagonal term *P*_12_, however, reverses directly from +0.5 to −0.5, and the complete matrix P represents every unit topography in the subspace simultaneously without choosing K.

The same hierarchy replicated independently in simulations and the public sustained-pain dataset (Fig. 6c–d). In simulations under stimulation gain (n = 300, *δ* = 0.3, g = 0.2; Fig. 6c), complete 3-vs-3 separation was highest for full P (83.2%, direction 96.1%) and off-diagonal *P*_offdiag_ (80.3%, 94.9%), dropped to 72.4% (92.1%) even when graded expression used the five exact oracle source maps, and fell further to 59.2% (90.3%) for *P*_diag_ alone. On the public sustained-pain dataset (n = 12; Fig. 6d), full P (10/12, +0.035, p = 0.023) and beta off-diagonal *P*_offdiag_ (9/12, +0.099, p = 0.014; exceeding beta *P*_diag_, +0.071, 8/12, p = 0.040) tracked rated thermal pain significantly, whereas 5-map graded shares (8/12, +0.023, p = 0.11) and hard labels (4/12, −0.009, p = 0.55) did not.

### 3.5 Within-patient consistency and robustness

Because proof-of-principle validation in six patients relies on internal consistency rather than population-level power, we examined every held-out block slope and tested stability across analysis parameters and single frequency bands (Fig. 7; Supplementary Table 3, Part B).

**Fig. 7.**
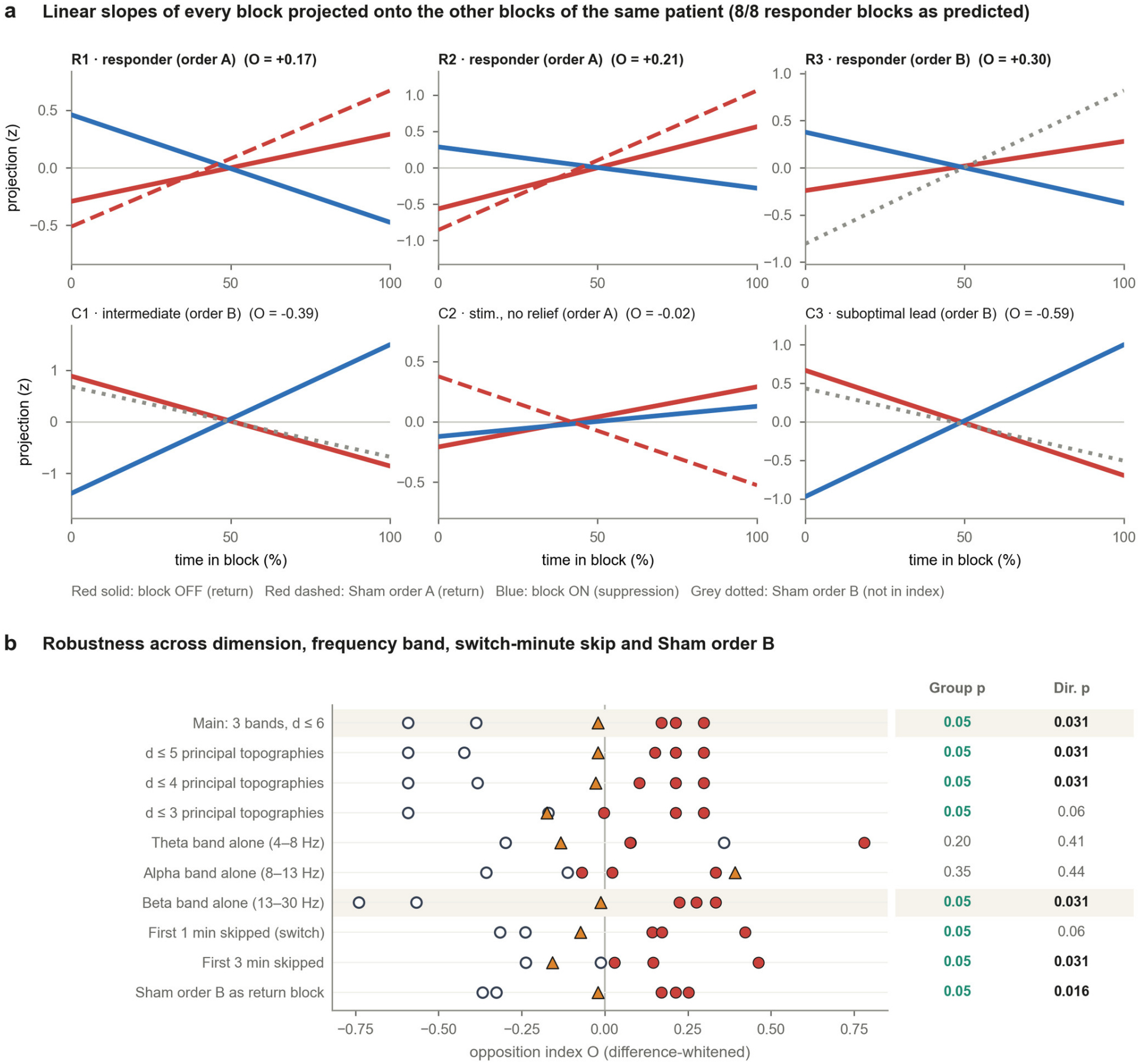
Within-patient block consistency, parameter robustness, and frequency-band specificity of microstate topographies (P, difference-whitened). a Linear leave-one-block-out slopes for every block of all six patients (red solid: block OFF; red dashed: Order A Sham; blue: block ON; grey dotted: Order B Sham, not used in the primary index). All 8/8 informative blocks in responders follow the predicted clinical direction. b Robustness of O, exact group p, and exact direction p across principal-topography dimension (d = 3–6), individual frequency bands, skipping the first 1 or 3 min after stimulator switches (2-min skip in Supplementary Table 3), and treating Order B Sham as a return block. Full values appear in Supplementary Table 3.

On held-out leave-one-block-out projections built solely from each patient’s other blocks, every single informative block of the three responders evolved in the clinically predicted direction (Fig. 7a). All five return blocks rose positively (R1 OFF +1.75, Sham +0.99; R2 OFF +2.83, Sham +3.60; R3 OFF +1.36 z/block) and all three suppression blocks declined (R1 ON −2.73; R2 ON −1.80; R3 ON −1.78). Among controls, C1 and C3 moved monotonically in the same direction across OFF and ON (inverting the leave-one-block-out slopes), consistent with session-time drift, whereas C2 exhibited weak, mutually inconsistent slopes (OFF +0.69, ON +0.62, Sham −1.00).

Order B’s Sham block, excluded from the primary index because it followed StimOFF rather than effective stimulation, provided an independent internal check (grey dotted lines in Fig. 7a). In responder R3, whose pain continued to intensify during Sham after StimOFF, the held-out Sham slope moved positively along the pain-return axis (+2.92; cosine with OFF +0.45, cosine with ON −0.20), whereas in C1 and C3 it followed their common time-drift axis. Including Order B Sham as a return block preserved complete separation (p = 0.05) and 6/6 sign separation (+0.17, +0.21, +0.25 vs. −0.33, −0.02, −0.37), while strengthening the exact direction test to its 64-assignment floor (p = 1/64 = 0.016; Fig. 7b).

Interestingly, decomposing responder block changes into mirrored versus orthogonal components showed that pain return and stimulation-induced relief are only partially antiparallel: the squared cosine between return and suppression slopes accounted for 1.9–8.9% of return-block variance in responders (R1: 4.1% OFF, 1.9% Sham; R2: 3.6% OFF, 5.5% Sham; R3: 8.9% OFF; expected chance 1/*D* = 1.6–5.6% across *D* = 18–63 features), meaning that onset and relief share a common axis while traversing partly distinct neural trajectories. Controls C1 and C3, in contrast, showed 15.0% and 35.1% repeated (same-direction) variance across OFF and ON.

Clinical separation remained invariant across the entire parameter robustness grid (Fig. 7b; Supplementary Table 3, Part B). Complete group separation (p = 0.05) and exact direction confirmation (p = 0.031) held simultaneously across subspace dimensions d = 4, 5, 6 (with d = 3 retaining group p = 0.05, direction p = 0.062) and after discarding the initial 2 or 3 minutes following every stimulator switch (skip 1 min: group p = 0.05, direction p = 0.062, 6/6 sign; skip 2 and 3 min: group p = 0.05, direction p = 0.031, 6/6 sign), ruling out acute switching or paresthesia-onset artefacts.

Finally, decomposing the pre-specified three-band index into single frequency bands identified beta oscillations as the physiological carrier while demonstrating the practical value of starting band-agnostically (Fig. 7b). Neither theta alone (group p = 0.20, direction p = 0.41) nor alpha alone (group p = 0.35, direction p = 0.44) separated the clinical groups, whereas beta alone (13–30 Hz) reproduced complete separation (p = 0.05), full 6/6 sign separation (+0.27, +0.33, +0.22 vs. −0.57, −0.01, −0.74), and exact direction confirmation (p = 0.031) with an even wider responder–control gap. The same spectral prominence appeared independently in the public sustained-pain dataset, where beta-band P led the single-band results (median +0.069, 8/12, p = 0.014; beta off-diagonal +0.099, 9/12, p = 0.014), while theta (p = 0.15) and alpha (p = 0.085) did not reach significance. In addition, the primary three-band framework attained complete separation and its exact direction floor before isolating beta, confirming that difference-whitened P absorbs two uninformative bands without forfeiting statistical power.

### 3.6 Shared beta-band topography and cross-patient transfer

Because beta-band topographies alone carried the clinical separation, we next tested whether the three independent responders changed along idiosyncratic scalp patterns or converged onto a common cortical topography (Fig. 8).

**Fig. 8.**
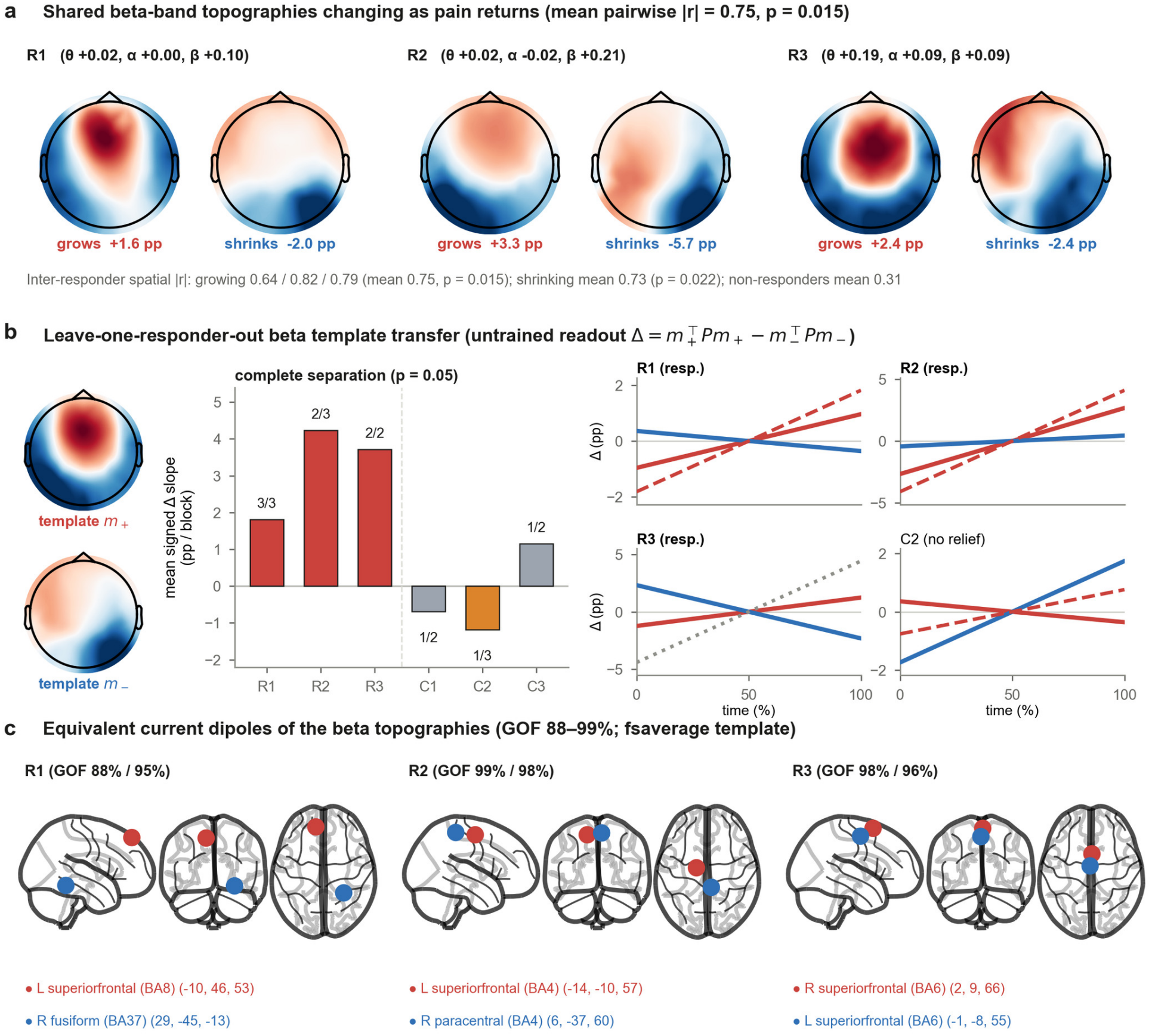
Shared beta-band topography of analgesia, cross-patient transfer, and source localisation. a Growing (*m*_+_) and shrinking (*m*_−_) beta-band topographies as pain returns in the three responders (polarities aligned visually; plain standardised band contributions to O shown in headings; eigenvalue changes in percentage points per block below each map). Inter-responder similarity significantly exceeds the subspace null (p = 0.015 growing, p = 0.022 shrinking). b Untrained leave-one-responder-out (LORO) beta template transfer. Left: grand mean templates (*m̄* _+_, *m̄* _−_). Centre: mean pain-signed slope of Δ = *m̄* ^⊤^_+_ *Pm̄* _+_ − *m̄* ^⊤^_−_ *Pm̄* _−_ across all six patients (complete separation, p = 0.05; block-direction hits printed at each bar). Right: linear within-block LORO Δ*_t_* slopes for the three responders and control C2 (colours and line styles as in Fig. 7a). c Equivalent current dipoles of the growing (red) and shrinking (blue) beta topographies on the fsaverage glass brain with goodness of fit (GOF), nearest Desikan–Killiany cortical region, Brodmann area, and MNI coordinates.

All three responders converged onto a closely matched pair of beta topographies as pain returned (Fig. 8a). Beta contributed positively to the multi-band index in every responder (plain standardised band contributions: R1 *θ* +0.02, *α* +0.00, *β* +0.10; R2 *θ* +0.02, *α* −0.02, *β* +0.21; R3 *θ* +0.19, *α* +0.09, *β* +0.09). As pain returned, a midline frontocentral beta topography consistently gained GFP-peak energy (R1 +1.6 pp, R2 +3.3 pp, R3 +2.4 pp per block), while an oblique fronto-occipital topography consistently shrank (R1 −2.0 pp, R2 −5.7 pp, R3 −2.4 pp). Pairwise spatial correlations across responders significantly exceeded the chance distribution generated inside each patient’s own resting beta subspace both for growing maps (pairwise |r| = 0.64, 0.82, 0.79; mean |r| = 0.750 vs. subspace null 0.381 ± 0.147, exact p = 0.015, 10,000 permutations) and for shrinking maps (|r| = 0.58, 0.80, 0.80; mean |r| = 0.727, p = 0.022). Non-responders showed no such convergence (mean pairwise |r| = 0.307, below the subspace null).

This shared midline beta pattern generalised out-of-patient as a zero-parameter scalar readout without fitting any parameters or whitening on the held-out individual (Fig. 8b). Projecting each held-out patient’s beta *P_t_* matrices onto the leave-one-responder-out (LORO) template (*m̄*_+_, *m̄*_−_) built solely from the other responders achieved complete 3-vs-3 group separation (exact p = 0.05). Every responder showed strong positive pain-signed slopes (R1 +1.81 pp/block, 3/3 blocks; R2 +4.23 pp/block, 2/3 blocks with OFF +5.58 and Sham +8.01 pp; R3 +3.71 pp/block, 2/2 blocks plus +9.95 pp in Order B Sham), whereas controls showed negative or weaker slopes (C1 −0.69, 1/2 blocks; C2 −1.18, 1/3 blocks; C3 +1.15, 1/2 blocks). The untrained beta template moved in the opposite direction in control C2 (−1.18 pp/block; OFF −1.59, ON +3.65 pp) and remained weaker in lower-limb DRG control C3 (+1.15 pp/block, 1/2 blocks) than in all three upper-limb median-nerve responders, confirming specificity to therapeutic analgesia rather than peripheral electrical stimulation.

Source modelling on the fsaverage head template showed that these beta topographies represent highly dipolar, physiologically plausible cortical generators (Fig. 8c). Single equivalent current dipoles explained 88–99% of scalp variance across all responders, localising every growing pain-return topography to superior frontal and midline sensorimotor cortex: left superior frontal BA8 in R1 (MNI −10, +46, +53; GOF 88%), left superior frontal BA4 in R2 (−14, −10, +57; GOF 99%), and right superior frontal BA6 in R3 (+2, +9, +66; GOF 98%). Shrinking maps localised to right fusiform BA37 in R1 (+29, −45, −13; GOF 95%), right paracentral BA4 in R2 (+6, −37, +60; GOF 98%), and left superior frontal BA6 in R3 (−1, −8, +55; GOF 96%). Although raw correlations with canonical broadband resting-state templates (Koenig et al. 2002; Custo et al. 2017; Koenig et al. 2024) were high (|r| = 0.81–0.92, closest to class D in R1/R3 and A/C in R2), none surpassed the 10,000-draw subspace null (*p*_best_ = 0.079–0.54), indicating patient-shared midline beta geometry rather than an exclusive match to a single broadband canonical class. Comparing the clinical responders’ grand-mean beta maps with the independent healthy-volunteer beta maps from ds008349 across the 43 shared electrodes revealed a matching dipole pair with inverted polarity: the acute-pain shrinking midline topography matched the chronic-pain growing topography (|r| = 0.723, subspace permutation p = 0.051, null mean 0.323), and the acute-pain growing oblique topography matched the chronic-pain shrinking topography (|r| = 0.779, p = 0.013, null mean 0.313), reflecting opposite beta dynamics during acute sensory desynchronisation versus chronic neuropathic pain return.

### 3.7 Topographical interpretability versus spectral MVPA

Finally, as a purely interpretive comparison on the clinical PLP recordings, we evaluated whether conventional single-patient spectral MVPA or spatial covariance could recover physiologically interpretable beta topographies on the exact same 64-channel data (Fig. 9; Supplementary Table 4, Part C).

**Fig. 9.**
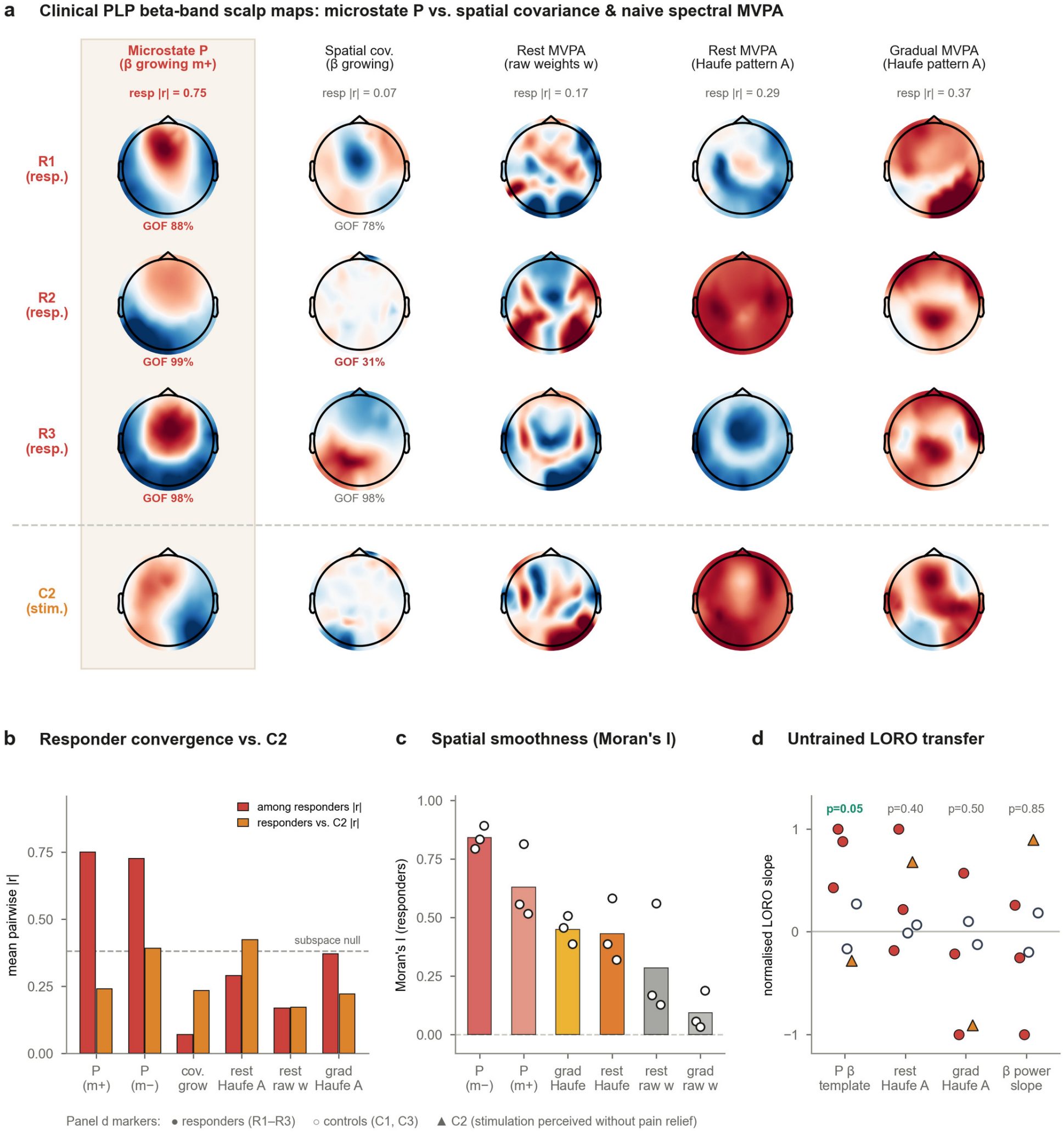
Secondary topographical interpretability comparison on clinical phantom limb pain (n = 6). a Beta-band scalp maps for the three responders (R1, R2, R3) and stimulation-without-relief control C2 comparing microstate P (*m*_+_, warm shaded column) against beta spatial covariance (growing eigenvector, labelled cov. grow in panel b), naive resting spectral MVPA raw weights (w) and Haufe forward patterns (A), and gradual-block spectral MVPA Haufe patterns (A); single-dipole GOF printed below potential-space maps and inter-responder mean |r| above each column. b Inter-responder topographical agreement (red bars) versus similarity to control C2 (amber bars; dashed line: beta subspace null). c Spatial smoothness across the 64 electrodes (Moran’s I; bars: responder means; open circles: individual responders). d Untrained leave-one-responder-out (LORO) cross-patient transfer (normalised pain-signed slopes across all six patients; exact group p-values above). Full numerical values appear in Supplementary Table 4, Part C.

Visual and quantitative comparison showed a wide interpretability gap between amplitude-free P and standard multivariate spectral decoders (Fig. 9a–c). Whereas P recovered clean, smooth, dipolar midline fields across all three responders (GOF 88–99%; Moran’s I = +0.629 growing, +0.841 shrinking) and a clearly distinct pattern in control C2, raw shrinkage-LDA weights on beta log power broke down into patchy electrode-level noise both at rest (Moran’s I = +0.285, responder |r| = 0.168) and on gradual blocks (Moran’s I = +0.092, |r| = 0.040). Transforming raw weights into Haufe et al. (2014) forward activation patterns (*A* = Σ*_x_w*) smoothed the maps only moderately (Moran’s I = +0.430 at rest, +0.450 on gradual blocks) without recovering a shared analgesic pattern: on resting anchors, Haufe patterns collapsed into uniform whole-head amplitude shifts of opposite sign across responders (mean signed r = −0.290, |r| = 0.290; L2-logistic regression matched this closely at r = −0.291, |r| = 0.291), aligned more closely with stimulation-only control C2 (|r| = 0.424) than responders aligned with one another, and correlated strongly with the wrong session-time pairing (|r| = 0.488 in R1, 0.856 in C3). Beta spatial covariance (growing eigenvector), despite living in the same scalp-potential space as P, lost both responder convergence (|r| = 0.070) and dipolarity (collapsing to GOF 31% in R2) as global amplitude swings dominated its eigenvectors. Consistent with their poor topographical convergence, none of the amplitude-bearing spectral or MVPA alternatives transferred out-of-patient (Fig. 9d; Supplementary Table 4, Part C). Whereas the untrained beta template of P separated responders from controls completely (p = 0.05, C2 −1.18 pp/block), untrained LORO templates constructed from resting spectral MVPA Haufe patterns (p = 0.40; assigning C2 the second-largest positive slope +1.21), resting raw weights (p = 0.55), gradual spectral MVPA Haufe patterns (p = 0.50), gradual raw weights (p = 0.40), and gradual beta log-power slopes (p = 0.85, C2 +0.78) all failed group separation. Only stripping global amplitude from gradual beta power slopes (gradual normalised beta power slope) recovered group separation (p = 0.05, C2 −0.13), though with substantially weaker inter-responder agreement (|r| = 0.464 vs. 0.750 for P), weaker rejection of C2, and without dipolar potential polarity. Thus, amplitude-free microstate topographies uniquely combined smooth, dipolar, cross-patient consistent, and strongly transferable cortical patterns from single clinical sessions.

## 4 Discussion

This study addressed a central methodological question in EEG analysis: when tracking a slowly changing brain state within an individual recording, what does a microstate representation genuinely add beyond conventional band power and spatial covariance, and why? Across simulations, an independent public thermal-pain dataset, and single-patient clinical neurostimulation sessions, a consistent picture emerges. Slowly evolving neural states manifest as continuous rotations in the spatial geometry of narrow-band cortical fields; this reorganisation is obscured by global amplitude fluctuations and flattened by discrete hard clustering, but preserved by the amplitude-free, cluster-free second-moment matrix of peak topographies. Our findings align naturally with dynamical-systems accounts of large-scale brain activity, in which macroscale states evolve along low-dimensional cortical manifolds shaped by interacting neural populations and neuromodulatory systems (Breakspear 2017; Shine et al. 2019; Michel and Koenig 2018). From this perspective, the failure of classical hard-labelled microstates across both empirical datasets, together with the fragility of fixed-template graded projections across cluster counts, reflects a mismatch with continuous state dynamics rather than estimation noise alone. Classical microstate segmentation treats brain dynamics as transitions between discrete, mutually exclusive prototypes. When an internal state such as analgesia or pain develops gradually over minutes, however, the underlying scalp potential distribution rotates continuously inside a low-dimensional subspace rather than jumping abruptly across fixed cluster boundaries.

Decomposing the topography matrix into diagonal resting-axis variances and strictly off-diagonal cross-terms clarified this geometric mechanism directly. Diagonal variances capture only expansion or contraction along fixed resting axes and fail whenever cortical activity shifts smoothly between them; off-diagonal terms directly encode those continuous rotations. Retaining the complete second-moment matrix therefore acts as a minimal, rotation-invariant summary of the subject’s spatial manifold without requiring arbitrary clustering heuristics. In addition, the clinical blocks showed that pain return and stimulation-induced analgesia are only partially antiparallel: while sharing a common axis, pain onset and suppression traverse partly orthogonal neural paths, consistent with dynamical asymmetries observed during loss and recovery of consciousness (Artoni et al. 2022) that static two-state resting contrasts cannot detect.

Methodologically, the framework bridges three active strands of quantitative EEG analysis: narrow-band microstate modelling (Férat et al. 2022), second-order covariance geometry on symmetric positive-definite manifolds (Barachant et al. 2012), and multivariate noise normalisation from representational similarity analysis (Walther et al. 2016; Diedrichsen and Kriegeskorte 2017). Standard Riemannian decoders operate on window-wise spatial covariance matrices *C* and retain global amplitude scaling, which enters the tangent space as a strong isotropic shift along the identity axis; even post-hoc trace normalisation (*C*/tr(*C*)) or block-wise Riemannian recentering still weights each sample quadratically by its instantaneous amplitude and cannot remove gradual gain drift unfolding within a continuous block. By contrast, constructing *P* = ⟨*xx*^⊤^⟩ from unit-norm GFP peaks performs amplitude normalisation before temporal averaging, yielding a unit-trace, polarity-invariant spatial-sign covariance summary on the projective topography subspace in which every peak contributes equally regardless of transient amplitude bursts. Pairing this representation with Ledoit–Wolf first-difference noise whitening (von Neumann et al. 1941; Rice 1984; Ledoit and Wolf 2004) then provides an empirical, noise-adaptive metric that accounts for window-to-window fluctuation structure without requiring parametric assumptions about trajectory shape, while preserving direct linear interpretability through quadratic forms *m*^⊤^ *Pm* and dipolar scalp eigenvectors.

A recurring challenge in single-session EEG is that overall oscillatory amplitude responds strongly to non-specific physiological and technical factors, including drowsiness, arousal drift, electrode impedance shifts, and direct entrainment or sensory paresthesia from electrical stimulation (Tagliazucchi and Laufs 2014; Bentley et al. 2016; Witjes et al. 2023). Our three-tier validation clarifies when amplitude-bearing spectral features succeed and when they break down. On brief, high-contrast sensory steps free of electrical confounds, as in the public sustained thermal-pain dataset, band power tracks stimulus-driven cortical desynchronisation readily. Yet even in those brief healthy-volunteer sessions, electrode power and spatial covariance remained substantially more susceptible to spontaneous within-run drift and between-run baseline shifts than amplitude-free topographies.

In prolonged clinical neurostimulation sessions, those same vulnerabilities become limiting. Resting-state power spectra overlapped across stimulation settings and drifted monotonically with session order, causing amplitude-bearing decoders to separate non-informative time pairings at rest. During gradual transitions, amplitude-bearing features misclassified non-analgesic stimulation paresthesia as therapeutic relief, whereas amplitude-free topographies excluded both forms of non-analgesic stimulation, dissociating true analgesia from paresthesia without pain relief and from high-amplitude stimulation delivered through a suboptimally positioned lead that failed to cover the painful stump. This separation held across heterogeneous stimulator platforms (current-controlled and voltage-controlled peripheral nerve stimulation as well as dorsal root ganglion stimulation), carrier frequencies, and sham designs (alternative contacts, sub-therapeutic amplitude, and zero-amplitude sham). Specifically, zero-amplitude sham occurred only in clinical controls (C2 and C3), never in responders, who all received active non-therapeutic current during sham (including matched-amplitude stimulation on an alternative contact pair in R1). In Order B control C3, the zero-amplitude sham block was excluded from the primary index altogether; in Order A control C2, blinded switching to 0 mA effectively provided a second stimulation-off transition alongside block OFF without pain relief, creating a direct empirical analogue of the stimulation-gain control that amplitude-bearing baselines misclassified as analgesia while P rejected it. Even normalising band power spatially across electrodes offered weaker protection than sampling unit-norm scalp fields at global-field-power maxima.

Beyond detection accuracy, amplitude-free topographies provided a consistent advantage in biophysical interpretability. Even in zero-confound simulations where spectral power and microstates decoded opposite transitions equally well, squaring channel amplitudes destroyed dipolar scalp polarity and blurred overlapping generators, whereas the eigenvectors of the topography matrix recovered both underlying cortical sources accurately. On real external thermal-pain EEG, amplitude suppression during pain caused spatial covariance to accumulate peripheral edge noise, whereas amplitude-free topographies preserved smooth, dipolar cortical fields. In clinical neurostimulation recordings, naive single-patient spectral MVPA produced patchy checkerboard electrode weights; even after transforming weights into forward activation patterns (Haufe et al. 2014), resting spectral decoders collapsed into diffuse whole-head amplitude shifts contaminated by session time and stimulation sensation, preventing cross-patient generalisation.

Starting band-agnostically across theta, alpha, and beta rhythms protected against post-hoc frequency selection while demonstrating that the framework absorbs uninformative bands without losing sensitivity. Once decomposed, beta-band reorganisation emerged consistently as the physiological carrier across both the clinical cohort and the external thermal-pain dataset. This beta specificity may initially appear unexpected alongside resting-state studies of chronic neuropathic pain that emphasise slower theta and alpha changes (Ploner et al. 2017; Mussigmann et al. 2022). Within a prolonged single recording, however, theta and alpha activity are heavily shaped by gradual shifts in vigilance and drowsiness (Tagliazucchi and Laufs 2014), whereas beta oscillations are tightly coupled to sensorimotor control, top-down predictive signalling, and the maintenance of a cortical “status quo” (Pfurtscheller and Lopes da Silva 1999; Engel and Fries 2010; Ploner et al. 2017). After limb amputation, deafferentation leaves sensorimotor circuits locked in an abnormal predictive state, and peripheral nerve stimulation directly injects structured afferent input that perturbs this beta regime (Kleeva et al. 2024). Thus, analgesia corresponded to a continuous spatial redistribution among competing beta-band cortical generators rather than a uniform change in overall beta power.

Source modelling of the beta topographies clarified why this spatial shift generalised across individuals despite heterogeneous clinical profiles. In every clinical responder, the beta generator that strengthened as pain returned localised close to the midline in superior frontal, premotor, and medial sensorimotor cortex, rather than in the lateral hand representation of primary somatosensory cortex, whereas analgesic stimulation shifted beta dominance toward more posterior cortical areas. This midline organisation explains why an untrained beta template transferred consistently between clinical responders with left- and right-sided leads (across unilateral and bilateral upper-limb amputations) while reversing in the stimulation-only control: lateral somatosensory cortex tracks side-specific tactile paresthesia, whereas medial frontal, supplementary motor, and cingulate–sensorimotor regions form a largely non-lateralised hub for pain appraisal and descending modulation during neurostimulation (Vogt 2005; Kishima et al. 2010; De Ridder and Vanneste 2016; May et al. 2021; Shirvalkar et al. 2023). Because single equivalent dipoles fitted on a template head model (fsaverage) with standard 64-channel positions summarise distributed cortical generators as an effective centre of activity rather than resolving individual Brodmann areas or deep cingulate subregions, these localisations should be interpreted at the macro-regional level (medial frontosensorimotor versus more posterior cortex). The same beta dipole pair also reappeared in the independent healthy-volunteer dataset with inverted polarity. This sign flip aligns naturally with known physiology: acute noxious heat triggers brief sensorimotor beta desynchronisation that interrupts the resting state (reducing midline beta representation), whereas switching off chronic neurostimulation allows a rigid midline beta state to re-emerge as phantom pain returns.

These methodological properties address practical challenges in clinical neuromodulation and single-subject translational neuroscience. Programming and titrating implanted neurostimulators (peripheral nerve, spinal cord, or deep brain stimulators) is inherently an individual-patient problem unfolding over minutes of wash-in and wash-out (Joosten and Franken 2020; Strand et al. 2021; Shirvalkar et al. 2023). Objective EEG biomarkers are urgently needed to verify genuine central target engagement, distinguish true analgesia from non-specific paresthesia or placebo drift, and guide adaptive closed-loop stimulation (Mekhail et al. 2020; Witjes et al. 2023; Kleeva et al. 2024). The clinical trajectory of our suboptimal dorsal root ganglion implantation case illustrates this translational role directly: although active stimulation of a single nerve root evoked clear paresthesia along the limb, it failed to reach the painful stump area or alleviate pain, ultimately requiring implantation of an additional electrode. An amplitude-free topographical readout that separates subjective peripheral paresthesia from central cortical reorganisation could flag inadequate target engagement during trial programming before committing to permanent implantation.

Two design features of our framework make it directly suited for such translational workflows. First, because each patient’s spatial coordinate basis is learned exclusively from brief pre-intervention resting anchors without touching or re-fitting on the transition blocks, the resulting readout is strictly out-of-block and ready for streaming, real-time evaluation as stimulation parameters change. Second, stripping instantaneous amplitude protects closed-loop controllers and longitudinal bedside monitors against false triggers driven by impedance drift, arousal fluctuations, or stimulation-induced global gain shifts. Beyond phantom limb pain, the same opposite-course evaluation, amplitude-free topographical matrix, and difference-based noise normalisation extend naturally to any paradigm tracking slow state transitions under amplitude confounds, including deep brain stimulation titration in movement and psychiatric disorders, transcranial electrical or magnetic neuromodulation, anaesthetic induction and emergence (Purdon et al. 2013; Chennu et al. 2016; Artoni et al. 2022), pharmacological wash-in/wash-out, neurofeedback training, and sustained alertness or fatigue monitoring.

Importantly, the utility of the method is not restricted to experimental designs with bidirectional, opposite-course transitions. The framework separates into two modular components: the amplitude-free, cluster-free topographical representation (P calibrated on resting anchors, optionally paired with difference-based noise normalisation) and the label-free opposition index O. Opposite-course reversals are required only when slow state evolution must be dissociated from monotonic session drift within a single recording in the absence of continuous external labels. Outside that setting, the same matrix representation P transfers directly to unidirectional longitudinal trajectories (such as post-stroke motor recovery, neurorehabilitation after spinal cord injury, multi-day adaptation to chronic neuromodulation, or neurodegenerative disease progression), where reversal blocks are neither expected nor clinically feasible; in those designs, baseline-anchored projections of P suppress between-session impedance and amplitude shifts while drift is controlled through repeated sessions, parallel sham or control cohorts, or longitudinal clinical scales. Likewise, in paradigms with continuous behavioural ratings, task-defined states, or stepped sensory protocols (as demonstrated here on ds008349), P can be regressed directly onto behavioural trajectories or compared across experimental conditions without requiring opposing ramps. Finally, once a physiological topographical axis has been identified in a discovery cohort (analogous to the midline-versus-posterior beta template transferred untrained across responders here), it can be evaluated as a fixed scalar readout in new patients or across brief multi-setting stimulation screens without withholding effective therapy to provoke symptom return.

### 4.1 Limitations and outlook

Several limitations bound the interpretation of the clinical demonstration. Most importantly, the clinical cohort comprises six patients, which restricts exact group randomisation inference and cannot establish population-level prevalence, sensitivity, or specificity across stimulation targets or amputation profiles. Accordingly, the clinical data serve as a proof-of-principle demonstration anchored by internal within-patient consistency, parameter stability, exclusion of non-analgesic stimulation sensation, and untrained cross-patient transfer. Second, the label-free opposition index O itself requires opposite-course transitions or stepped reversals to separate slow state change from monotonic session drift within a single recording (whereas unidirectional or multi-session applications of P rely on external controls, longitudinal clinical ratings, or pre-established templates), and all variants require clean artefact rejection prior to narrow-band filtering, since residual ocular or muscular transients can distort the topographies. Finally, unlike the public thermal-pain dataset, clinical block endpoints were defined by patient reports of pain return or relief rather than continuous minute-by-minute ratings, precluding direct curve-shape matching between neural and perceptual trajectories. Prospective studies combining larger clinical cohorts, individual neuroimaging, and continuous symptom ratings will be needed to test whether the midline beta template can serve as a generalisable readout across chronic pain conditions and neuromodulation modalities.

## 5 Conclusion

Representing narrow-band EEG windows by the cluster-free second-moment matrix of unit-norm GFP peak topographies, calibrated exclusively on resting anchors and evaluated through difference-based noise whitening across opposite-course transitions, dissociates gradual cortical state reorganisation from session-time drift and intervention-induced amplitude shifts. Validated across simulations, an independent public thermal-pain dataset, and single-patient clinical neurostimulation sessions, the framework shows why off-diagonal topographical rotations overcome the fragility of discrete microstate clustering, why amplitude-free topographies resist drift and preserve dipolar cortical generators where spectral power and naive MVPA fail, and reveals a transferable midline beta-band signature of neuromodulatory analgesia with direct relevance for objective single-patient monitoring and adaptive neuromodulation.

## Statements and Declarations

## Data Availability

Public sustained-pain data are openly available on OpenNeuro (ds008349; Champagne et al. 2026). Clinical EEG data cannot be shared publicly due to patient privacy regulations.

## Acknowledgements

We thank Dr. Mikhail Lebedev for the initial suggestions and discussions that motivated the exploration of EEG correlates of neuromodulatory pain relief.

## Ethics approval and consent

The study was approved by the Ethical Committee of the Far East Federal University Biomedicine School (Protocol No. 4; April 16, 2021; registered at ClinicalTrials.gov as NCT05650931) and by the Ethical Committee of the Federal Center of Brain Research and Neurotechnologies of the Federal Medical and Biological Agency (Protocol No. 02/16-09-24; September 16, 2024), and was conducted in accordance with the Declaration of Helsinki. All participants provided written informed consent prior to participation.

## Data and code availability

Public sustained-pain data are openly available on OpenNeuro (ds008349; Champagne et al. 2026). Clinical EEG data cannot be shared publicly due to patient privacy regulations.

