## Supplementary Information for "The shape of relief: cluster-free EEG microstates, unlike band power, follow the analgesic course of neuromodulation within single patients"


**Supplementary Table 1.** Simulation results (n = 300 simulated subjects per condition, difference-whitened). Top: median [interquartile range] of the opposition index O across seven single-subject scenarios. Middle: null calibration over 20,000 simulated 6-subject studies (percentage of studies reaching complete 3-vs-3 separation, nominal 5.0%, and exact direction test p = 1/64, nominal 1.56%), followed by percentage of 4,000 simulated studies achieving complete 3-vs-3 group separation (Sep.) and exact direction confirmation in responders (Dir., p = 1/64) across stimulation-gain and state-effect sweeps, plus false direction hits under stimulation gain alone (g = 0.2, $\delta$ = 0). Bottom: ground-truth cortical source recovery (n = 100 subjects per regime) reporting individual growing/shrinking source |r|, joint pair recovery $\min(|r_{\text{grow}}|, |r_{\text{shrink}}|)$, and alignment of $m_+$ with the dominant resting covariance mode (rest PC1) across dominant (S1/S2 at g = 0, +0.2, −0.2), zero-state gain control ($\delta$ = 0, g = +0.2), and non-dominant (S3/S4 at g = 0, +0.2) regimes. Separate Monte Carlo cohorts of 300 simulated subjects were generated for the single-scenario tests, gain sweep, effect-size sweep, and ablation, accounting for minor sampling variation at shared parameter points.

| Scenario | Microstate topographies (P) | Graded expression | Hard labels | Norm. power topo. | Log power | Tangent cov. |
| --- | --- | --- | --- | --- | --- | --- |
| State (linear, $\delta$ = 0.3) | +0.54 [+0.42, +0.66] | +0.65 [+0.50, +0.77] | +0.73 [+0.60, +0.83] | +0.49 [+0.36, +0.58] | +0.48 [+0.35, +0.58] | +0.53 [+0.41, +0.61] |
| State (saturating, $\delta$ = 0.3) | +0.42 [+0.28, +0.55] | +0.51 [+0.35, +0.68] | +0.62 [+0.45, +0.75] | +0.37 [+0.24, +0.49] | +0.38 [+0.24, +0.49] | +0.41 [+0.28, +0.53] |
| Stimulation gain (g = 0.2) | +0.00 [-0.14, +0.16] | +0.01 [-0.20, +0.21] | +0.01 [-0.22, +0.25] | -0.01 [-0.13, +0.11] | +0.35 [+0.21, +0.49] | +0.38 [+0.25, +0.52] |
| Time gain (k = 0.4) | +0.00 [-0.15, +0.13] | -0.01 [-0.28, +0.20] | -0.04 [-0.29, +0.23] | -0.02 [-0.13, +0.11] | -0.37 [-0.49, -0.25] | -0.42 [-0.53, -0.27] |
| Time composition (c = 0.3) | -0.56 [-0.66, -0.44] | -0.73 [-0.83, -0.60] | -0.74 [-0.84, -0.61] | -0.48 [-0.60, -0.37] | -0.49 [-0.59, -0.38] | -0.49 [-0.61, -0.38] |
| State + time gain | +0.53 [+0.41, +0.65] | +0.64 [+0.47, +0.78] | +0.72 [+0.57, +0.83] | +0.50 [+0.37, +0.59] | -0.33 [-0.45, -0.20] | -0.35 [-0.46, -0.23] |
| No effect | -0.01 [-0.13, +0.13] | +0.00 [-0.21, +0.23] | -0.01 [-0.25, +0.23] | -0.00 [-0.13, +0.13] | +0.01 [-0.13, +0.14] | +0.01 [-0.15, +0.14] |

| Study-level test (3 responders vs 3 controls) | Microstate topographies (P) | Graded expression | Hard labels | Norm. power topo. | Log power | Tangent cov. |
| --- | --- | --- | --- | --- | --- | --- |
| Null calibration: independent blocks (Sep. / Dir.) | 5.25% / 1.12% | 4.9% / 1.23% | 5.1% / 1.18% | 4.8% / 0.97% | 5.1% / 1.16% | 5.1% / 1.25% |
| Null calibration: random time effects (Sep. / Dir.) | 4.9% / 0.15% | 5.0% / 0.11% | 5.0% / 0.08% | 5.1% / 0.13% | 4.9% / 0.00% | 4.7% / 0.01% |
| Stimulation gain alone (g = 0.2, $\delta$ = 0, Sep. / false Dir.) | 5.3% / 1.55% | 4.7% / 1.35% | 4.7% / 1.70% | 4.7% / 1.93% | 4.7% / 67.80% | 5.8% / 72.08% |
| Gain sweep ($\delta$ = 0.3): g = 0.00 (Sep. / Dir.) | 86.6% / 95.9% | 73.5% / 92.5% | 77.8% / 92.7% | 84.4% / 91.9% | 82.7% / 90.8% | 82.3% / 88.9% |
| Gain sweep ($\delta$ = 0.3): g = 0.05 (Sep. / Dir.) | 86.6% / 96.9% | 74.8% / 93.3% | 78.0% / 95.2% | 87.6% / 95.1% | 83.7% / 94.0% | 83.1% / 96.9% |
| Gain sweep ($\delta$ = 0.3): g = 0.10 (Sep. / Dir.) | 78.9% / 95.0% | 66.9% / 91.6% | 72.6% / 93.9% | 80.8% / 92.7% | 63.6% / 97.3% | 61.3% / 97.1% |
| Gain sweep ($\delta$ = 0.3): g = 0.20 (Sep. / Dir.) | 80.5% / 95.2% | 66.9% / 88.2% | 71.5% / 91.9% | 80.4% / 90.2% | 41.8% / 99.0% | 41.8% / 100.0% |
| Gain sweep ($\delta$ = 0.3): g = 0.40 (Sep. / Dir.) | 86.4% / 98.0% | 74.8% / 94.4% | 80.1% / 91.0% | 84.7% / 97.9% | 20.0% / 100.0% | 20.3% / 100.0% |
| Effect sweep (g = 0.2): $\delta$ = 0 (Sep. / Dir.) | 5.0% / 1.2% | 4.7% / 1.4% | 4.7% / 1.3% | 5.1% / 1.6% | 4.8% / 77.1% | 5.1% / 77.5% |
| Effect sweep (g = 0.2): $\delta$ = 0.075 (Sep. / Dir.) | 8.6% / 5.0% | 7.0% / 4.7% | 8.3% / 5.8% | 7.6% / 5.2% | 5.8% / 79.6% | 5.9% / 83.8% |
| Effect sweep (g = 0.2): $\delta$ = 0.15 (Sep. / Dir.) | 20.9% / 33.0% | 19.9% / 32.7% | 26.4% / 36.4% | 23.4% / 28.0% | 13.3% / 87.6% | 12.5% / 89.6% |
| Effect sweep (g = 0.2): $\delta$ = 0.225 (Sep. / Dir.) | 47.0% / 61.5% | 39.4% / 59.9% | 46.5% / 68.3% | 47.5% / 64.6% | 23.8% / 95.0% | 21.8% / 94.8% |
| Effect sweep (g = 0.2): $\delta$ = 0.3 (Sep. / Dir.) | 81.1% / 94.9% | 65.9% / 91.5% | 70.0% / 90.7% | 78.5% / 93.2% | 43.4% / 97.8% | 42.8% / 99.0% |
| Effect sweep (g = 0.2): $\delta$ = 0.45 (Sep. / Dir.) | 98.5% / 100.0% | 91.5% / 100.0% | 94.0% / 100.0% | 99.0% / 100.0% | 83.1% / 100.0% | 80.5% / 100.0% |
| State + compositional drift ($\delta$ = 0.3, c = 0.3, Sep. / Dir.) | 31.0% / 24.6% | 27.1% / 13.4% | 33.5% / 21.0% | 29.7% / 23.8% | 30.4% / 6.2% | 33.1% / 7.7% |

| **Regime and method (n = 100)** | **Growing source** | **Shrinking source** | **Joint min (both)** | **$m_+$ vs. rest PC1** |
|---|---|---|---|---|
| S1↑/S2↓ ($\delta$ = 0.3, g = 0): P | 0.877 [0.839, 0.902] | 0.839 [0.773, 0.876] | 0.812 [0.732, 0.841] | 0.721 [0.682, 0.755] |
| S1↑/S2↓ ($\delta$ = 0.3, g = 0): Spatial cov. | 0.885 [0.729, 0.953] | 0.816 [0.695, 0.922] | 0.713 [0.563, 0.797] | 0.739 [0.554, 0.868] |
| S1↑/S2↓ ($\delta$ = 0.3, g = 0): Log power | 0.256 [0.200, 0.299] | — | 0.640 [0.557, 0.701] (sq.) | — |
| S1↑/S2↓ ($\delta$ = 0.3, g = +0.2): P | 0.877 [0.839, 0.902] | 0.839 [0.773, 0.876] | 0.812 [0.730, 0.841] | 0.721 [0.682, 0.755] |
| S1↑/S2↓ ($\delta$ = 0.3, g = +0.2): Spatial cov. | 0.983 [0.973, 0.989] | 0.328 [0.276, 0.372] | 0.328 [0.276, 0.372] | 0.978 [0.968, 0.987] |
| S1↑/S2↓ ($\delta$ = 0.3, g = −0.2): P | 0.877 [0.839, 0.902] | 0.839 [0.773, 0.876] | 0.812 [0.732, 0.841] | 0.721 [0.682, 0.755] |
| S1↑/S2↓ ($\delta$ = 0.3, g = −0.2): Spatial cov. | 0.326 [0.246, 0.418] | 0.974 [0.965, 0.982] | 0.326 [0.246, 0.418] | 0.153 [0.101, 0.219] |
| Null gain control ($\delta$ = 0, g = +0.2): P | 0.408 [0.223, 0.785] | 0.441 [0.176, 0.773] | 0.197 [0.097, 0.375] | 0.499 [0.261, 0.741] |
| Null gain control ($\delta$ = 0, g = +0.2): Spatial cov. | 0.950 [0.932, 0.958] | 0.170 [0.147, 0.188] | 0.170 [0.147, 0.188] | 0.996 [0.991, 0.998] |
| S3↑/S4↓ ($\delta$ = 0.3, g = 0): P | 0.977 [0.964, 0.984] | 0.972 [0.958, 0.982] | 0.963 [0.946, 0.972] | 0.294 [0.234, 0.364] |
| S3↑/S4↓ ($\delta$ = 0.3, g = 0): Spatial cov. | 0.964 [0.920, 0.979] | 0.933 [0.788, 0.965] | 0.883 [0.656, 0.958] | 0.329 [0.213, 0.556] |
| S3↑/S4↓ ($\delta$ = 0.3, g = 0): Log power | 0.070 [0.029, 0.107] | — | 0.774 [0.739, 0.794] (sq.) | — |
| S3↑/S4↓ ($\delta$ = 0.3, g = +0.2): P | 0.977 [0.964, 0.984] | 0.972 [0.958, 0.982] | 0.963 [0.946, 0.972] | 0.294 [0.234, 0.364] |
| S3↑/S4↓ ($\delta$ = 0.3, g = +0.2): Spatial cov. | 0.543 [0.491, 0.631] | 0.477 [0.205, 0.821] | 0.414 [0.205, 0.579] | 0.979 [0.958, 0.990] |

**Supplementary Table 2.** Public sustained-pain dataset (OpenNeuro ds008349; Champagne et al. 2026; n = 12, difference-whitened). Part A reports opposition indices O across all four recordings, within-subject heat reproducibility R (rated vs. passive heat), and cross-modal transfer C (rated heat vs. rated sound); each cell shows median, number of positive participants out of 12, and exact one-sided sign-flip p-value (4,096 assignments). Part B reports spontaneous within-run time drift (held-out leave-one-level-out AUC across all four runs), between-run shift AUC (matched rated vs. passive heat), and dimensionless Mahalanobis pain-to-confound ratios ($d_{\text{pain}}/d_{\text{time}}$ and $d_{\text{pain}}/d_{\text{run}}$), with exact paired sign-flip tests against P. Part C reports beta- and alpha-band topographical fidelity on the 43 clean electrodes shared across all 12 participants.

| Part A. Step opposition and axis alignment | Heat (rated) O | Heat (passive) O | Sound (rated) O | Sound (passive) O | Heat reprod. R | Rated heat–sound C |
| --- | --- | --- | --- | --- | --- | --- |
| Microstate topographies (P) | +0.035 (10/12, p = 0.023) | +0.008 (6/12, p = 0.32) | +0.001 (6/12, p = 0.41) | -0.027 (2/12, p = 0.98) | +0.113 (8/12, p = 0.09) | -0.029 (5/12, p = 0.62) |
| Microstate topographies (P, beta only) | +0.069 (8/12, p = 0.014) | -0.007 (6/12, p = 0.54) | -0.057 (3/12, p = 0.89) | -0.062 (3/12, p = 0.96) | +0.170 (8/12, p = 0.18) | -0.040 (5/12, p = 0.71) |
| Off-diagonal P (beta only) | +0.099 (9/12, p = 0.014) | +0.007 (6/12, p = 0.58) | -0.067 (4/12, p = 0.88) | -0.011 (5/12, p = 0.89) | +0.112 (9/12, p = 0.14) | -0.043 (4/12, p = 0.86) |
| Own 5 maps: graded shares | +0.023 (8/12, p = 0.11) | -0.020 (5/12, p = 0.75) | +0.034 (7/12, p = 0.25) | -0.025 (4/12, p = 0.83) | -0.112 (5/12, p = 0.63) | -0.119 (5/12, p = 0.90) |
| Own 5 maps: graded expression | +0.042 (8/12, p = 0.07) | -0.012 (5/12, p = 0.72) | +0.042 (8/12, p = 0.21) | -0.030 (4/12, p = 0.95) | +0.058 (6/12, p = 0.39) | -0.162 (5/12, p = 0.76) |
| Classical microstates (hard labels) | -0.009 (4/12, p = 0.55) | -0.011 (5/12, p = 0.32) | +0.005 (6/12, p = 0.22) | -0.028 (4/12, p = 0.92) | +0.108 (9/12, p = 0.18) | -0.108 (5/12, p = 0.80) |
| Normalised power topography | +0.055 (10/12, p = 0.003) | -0.002 (6/12, p = 0.62) | +0.008 (8/12, p = 0.17) | -0.028 (3/12, p = 0.98) | +0.145 (9/12, p = 0.037) | -0.003 (6/12, p = 0.32) |
| Relative band power | +0.047 (9/12, p = 0.009) | +0.004 (6/12, p = 0.53) | +0.002 (6/12, p = 0.23) | -0.004 (6/12, p = 0.82) | +0.057 (8/12, p = 0.045) | +0.062 (8/12, p = 0.14) |
| Absolute band power | +0.056 (9/12, p = 0.004) | -0.001 (6/12, p = 0.56) | -0.001 (6/12, p = 0.26) | -0.028 (3/12, p = 0.95) | +0.131 (8/12, p = 0.08) | +0.024 (6/12, p = 0.29) |
| Spatial covariance (tangent) | +0.027 (8/12, p = 0.05) | -0.016 (4/12, p = 0.64) | -0.014 (5/12, p = 0.29) | -0.030 (3/12, p = 0.88) | +0.099 (8/12, p = 0.07) | +0.001 (6/12, p = 0.59) |
| Regional power & band ratios | +0.207 (10/12, p = 0.002) | +0.073 (7/12, p = 0.10) | -0.024 (5/12, p = 0.68) | -0.036 (3/12, p = 0.91) | +0.227 (10/12, p = 0.05) | +0.112 (9/12, p = 0.12) |

| Part B. Within-run drift and between-run shift | 4-run time-drift AUC (lower = better) | Paired vs. P (P < base) | Between-run AUC (lower = better) | Paired vs. P (P < base) | Pain/time SNR ($d_{\text{pain}}/d_{\text{time}}$) | Paired vs. P (P > base) | Pain/run SNR ($d_{\text{pain}}/d_{\text{run}}$) | Paired vs. P (P > base) |
| --- | --- | --- | --- | --- | --- | --- | --- | --- |
| Microstate topographies (P, ref.) | 0.900 | ref. | 0.978 | ref. | 0.63 | ref. | 0.62 | ref. |
| Normalised power topography | 0.952 | 12/12 (p = 0.0002) | 1.000 | 9/12 (p = 0.002) | 0.50 | 10/12 (p = 0.003) | 0.48 | 12/12 (p = 0.0002) |
| Relative band power | 0.916 | 8/12 (p = 0.22) | 0.986 | 8/12 (p = 0.012) | 0.61 | 6/12 (p = 0.37) | 0.61 | 5/12 (p = 0.38) |
| Absolute band power | 0.975 | 12/12 (p = 0.0002) | 1.000 | 9/12 (p = 0.002) | 0.49 | 10/12 (p = 0.002) | 0.47 | 12/12 (p = 0.0002) |
| Spatial covariance (tangent) | 0.982 | 12/12 (p = 0.0002) | 0.999 | 9/12 (p = 0.002) | 0.61 | 7/12 (p = 0.22) | 0.52 | 9/12 (p = 0.002) |
| Regional power & band ratios | 0.821 | 2/12 (p = 1.00) | 0.868 | 2/12 (p = 1.00) | 0.64 | 6/12 (p = 0.77) | 0.63 | 5/12 (p = 0.71) |
| Own 5 maps: graded shares | 0.654 | 0/12 (p = 1.00) | 0.721 | 0/12 (p = 1.00) | 0.77 | 5/12 (p = 0.92) | 0.96 | 2/12 (p = 1.00) |
| Own 5 maps: graded expression | 0.740 | 1/12 (p = 1.00) | 0.793 | 0/12 (p = 1.00) | 0.72 | 5/12 (p = 0.92) | 0.73 | 2/12 (p = 0.98) |
| Classical microstates (hard labels) | 0.650 | 0/12 (p = 1.00) | 0.736 | 0/12 (p = 1.00) | 0.90 | 2/12 (p = 0.98) | 0.99 | 1/12 (p = 1.00) |

*Paired O comparisons in Part A (rated heat): P > classical microstates in 10/12 participants (p = 0.0027) and P > tangent covariance in 9/12 (p = 0.029). Among the multi-electrode spatial representations (P, normalised power topography, absolute band power, and tangent covariance), P yields both the lowest within-run drift AUC (12/12, p = 0.0002) and the highest dimensionless pain-to-run SNR ($d_{\text{pain}}/d_{\text{run}}$).*

| Part C. Topographical fidelity (43 common ch., n = 12) | Beta Moran's I (med) | Paired vs. $P_{\text{shrink}}$ | Alpha Moran's I (med) | Paired vs. $P_{\text{grow}}$ | Beta inter-subj. $\lvert r \rvert$ | Alpha inter-subj. $\lvert r \rvert$ | Beta / Alpha dipole GOF (%) |
| --- | --- | --- | --- | --- | --- | --- | --- |
| Microstate P (shrinking $m_-$) | +0.738 | ref. | +0.609 | — | 0.383 | 0.387 | 91.2% / 90.7% |
| Microstate P (growing $m_+$) | +0.580 | — | +0.647 | ref. | 0.287 | 0.405 | 85.0% / 86.8% |
| Spatial covariance (growing) | +0.208 | 10/12 (p = 0.007) | +0.398 | 10/12 (p = 0.002) | 0.207 | 0.219 | 68.7% / 64.7% |
| Log power step slope | +0.420 | 11/12 (p = 0.006) | +0.295 | 12/12 (p = 0.0002) | 0.236 | 0.306 | — |
| Spectral MVPA (Haufe pattern A) | +0.446 | 11/12 (p = 0.006) | +0.332 | 12/12 (p = 0.0002) | 0.229 | 0.310 | — |
| Spectral MVPA (raw LDA weights w) | +0.043 | 12/12 (p = 0.0002) | -0.048 | 12/12 (p = 0.0002) | 0.125 | 0.135 | — |

*Paired single-dipole GOF comparisons on 43 common channels (fsaverage BEM, potential-space topographies): beta $P_{\text{shrink}}$ > cov in 8/12 (p = 0.023), beta $P_{\text{grow}}$ > cov in 8/12 (p = 0.011); alpha $P_{\text{shrink}}$ > cov in 9/12 (p = 0.010), alpha $P_{\text{grow}}$ > cov in 9/12 (p = 0.0037).*

**Supplementary Table 3.** Clinical phantom limb pain cohort ($n = 6$; R1–R3: responders; C1–C3: controls): individual opposition indices $O$, exact group-contrast p-value (smallest attainable $1/20 = 0.05$), exact responder direction-test p-value (smallest attainable $1/32 = 0.031$, or $1/64 = 0.016$ when Order B Sham is included), sign separation (all 3 responders $> 0$ and all 3 controls $< 0$), and held-out block direction hits (responders out of 8 blocks / controls out of 7 blocks). Part A compares all nine feature families under difference-whitening and plain difference-standardisation; Part B lists all robustness analyses of microstate topographies (P).

| Analysis / Feature family | R1 | R2 | R3 | C1 | C2 | C3 | Group p | Dir. p | Sign 6/6 | LOO blocks (R / C) |
|---|---|---|---|---|---|---|---|---|---|---|
| **Part A. Feature families (difference-whitened)** | | | | | | | | | | |
| Microstate topographies (P) | +0.17 | +0.21 | +0.30 | -0.39 | -0.02 | -0.59 | 0.05 | 0.031 | yes | 8/8 · 1/7 |
| Own 5 maps: graded shares | +0.22 | +0.26 | +0.32 | -0.28 | -0.20 | -0.58 | 0.05 | 0.06 | yes | 7/8 · 0/7 |
| Own 5 maps: graded expression | +0.12 | +0.20 | +0.30 | -0.26 | -0.13 | -0.63 | 0.05 | 0.06 | yes | 7/8 · 1/7 |
| Normalised power topography | +0.22 | +0.18 | +0.27 | -0.36 | +0.02 | -0.26 | 0.05 | 0.031 | no | 8/8 · 2/7 |
| Relative band power | +0.07 | +0.24 | +0.20 | -0.33 | +0.01 | -0.29 | 0.05 | 0.19 | no | 6/8 · 2/7 |
| Absolute band power | +0.18 | +0.19 | +0.33 | -0.23 | +0.12 | -0.31 | 0.05 | 0.06 | no | 7/8 · 3/7 |
| Spatial covariance (tangent) | +0.14 | +0.16 | +0.36 | -0.20 | +0.10 | -0.51 | 0.05 | 0.06 | no | 7/8 · 3/7 |
| Regional power & band ratios | -0.13 | +0.18 | +0.71 | +0.15 | +0.44 | -0.47 | 0.30 | 0.25 | no | 5/8 · 5/7 |
| Classical microstates (hard labels) | -0.15 | +0.35 | +0.01 | +0.03 | -0.09 | -0.48 | 0.25 | 0.16 | no | 6/8 · 3/7 |
| **Part A2. Feature families (plain difference-standardised, no whitening)** | | | | | | | | | | |
| Microstate topographies (P) (plain) | +0.13 | +0.21 | +0.38 | -0.49 | +0.07 | -0.33 | 0.05 | 0.031 | no | — |
| Own 5 maps: graded shares (plain) | +0.21 | -0.11 | +0.53 | -0.27 | -0.25 | -0.50 | 0.05 | 0.12 | no | — |
| Own 5 maps: graded expression (plain) | +0.12 | -0.07 | +0.47 | -0.23 | -0.22 | -0.46 | 0.05 | 0.12 | no | — |
| Normalised power topography (plain) | +0.17 | -0.12 | +0.44 | -0.12 | +0.02 | -0.63 | 0.15 | 0.12 | no | — |
| Relative band power (plain) | -0.56 | +0.21 | +0.86 | -0.19 | +0.10 | -0.74 | 0.20 | 0.16 | no | — |
| Absolute band power (plain) | -0.02 | +0.24 | +0.83 | -0.18 | +0.71 | -0.83 | 0.20 | 0.06 | no | — |
| Spatial covariance (tangent) (plain) | +0.04 | +0.05 | +0.55 | -0.51 | +0.38 | -0.62 | 0.15 | 0.031 | no | — |
| Regional power & band ratios (plain) | -0.22 | +0.27 | +0.92 | -0.27 | +0.65 | -0.92 | 0.20 | 0.06 | no | — |
| Classical microstates (hard labels) (plain) | -0.16 | +0.30 | +0.15 | -0.10 | -0.06 | -0.56 | 0.15 | 0.12 | no | — |
| **Part B. Robustness checks of microstate topographies (P, difference-whitened)** | | | | | | | | | | |
| Principal topographies $d \leq 5$ | +0.15 | +0.21 | +0.30 | -0.42 | -0.02 | -0.59 | 0.05 | 0.031 | yes | — |
| Principal topographies $d \leq 4$ | +0.10 | +0.21 | +0.30 | -0.38 | -0.03 | -0.59 | 0.05 | 0.031 | yes | — |
| Principal topographies $d \leq 3$ | -0.00 | +0.21 | +0.30 | -0.17 | -0.17 | -0.59 | 0.05 | 0.06 | no | — |
| Theta band alone (4–8 Hz) | +0.08 | +0.08 | +0.78 | +0.36 | -0.13 | -0.30 | 0.20 | 0.41 | no | — |
| Alpha band alone (8–13 Hz) | -0.07 | +0.02 | +0.33 | -0.36 | +0.39 | -0.11 | 0.35 | 0.44 | no | — |
| Beta band alone (13–30 Hz) | +0.27 | +0.33 | +0.22 | -0.57 | -0.01 | -0.74 | 0.05 | 0.031 | yes | — |
| First 1 min skipped (switch) | +0.14 | +0.17 | +0.42 | -0.32 | -0.07 | -0.24 | 0.05 | 0.06 | yes | — |
| First 2 min skipped | +0.11 | +0.09 | +0.32 | -0.24 | -0.14 | -0.22 | 0.05 | 0.031 | yes | — |
| First 3 min skipped | +0.15 | +0.03 | +0.46 | -0.24 | -0.16 | -0.01 | 0.05 | 0.031 | yes | — |
| Order B Sham included as return block | +0.17 | +0.21 | +0.25 | -0.33 | -0.02 | -0.37 | 0.05 | 0.016 | yes | — |

**Supplementary Table 4.** Resting-anchor decoding across feature families, cross-dataset ablation of the second-moment matrix P, and secondary topographical interpretability comparison on clinical PLP. Part A reports held-out AUC ($p < 0.05$ in bold, 1,000 permutations) on static resting anchors. Part B reports the clinical PLP ablation ($n = 6$, difference-whitened) across P decompositions and $K = 4–8$ maps plus the matched simulation ablation ($n = 300$, $\delta = 0.3$, $g = 0.2$). Part C compares beta-band scalp maps from P against spatial covariance, naive spectral MVPA (resting anchors and gradual blocks; raw LDA weights w and Haufe et al. 2014 forward patterns A), and gradual power slopes across responders and control C2.

| Part A. Resting-anchor decoding | Pain pairing sig. (R / C) | Wrong pairings sig. (/12) | R1 pain / w1 / w2 | R2 pain / w1 / w2 | R3 pain / w1 / w2 | C1 pain / w1 / w2 | C2 pain / w1 / w2 | C3 pain / w1 / w2 |
|---|---|---|---|---|---|---|---|---|
| Microstate topographies (P) | 1/3 · 1/3 | 0/12 | **0.73** / 0.68 / 0.69 | 0.57 / 0.58 / 0.52 | 0.66 / 0.53 / 0.67 | 0.65 / 0.61 / 0.60 | **0.82** / 0.72 / 0.69 | 0.64 / 0.66 / 0.57 |
| Normalised power topography | 0/3 · 0/3 | 3/12 | 0.53 / **0.78** / **0.77** | 0.57 / 0.51 / 0.58 | 0.58 / 0.58 / **0.79** | 0.53 / 0.69 / 0.44 | 0.65 / 0.63 / 0.64 | 0.52 / 0.68 / 0.69 |
| Relative band power | 0/3 · 0/3 | 6/12 | 0.57 / **0.72** / **0.81** | 0.54 / 0.52 / 0.54 | 0.64 / **0.80** / **0.85** | 0.45 / 0.66 / 0.39 | 0.68 / 0.68 / 0.62 | 0.56 / **0.77** / **0.72** |
| Absolute band power | 0/3 · 1/3 | 5/12 | 0.58 / **0.78** / **0.77** | 0.62 / 0.59 / 0.54 | 0.62 / 0.66 / **0.80** | 0.52 / 0.69 / 0.45 | **0.83** / 0.67 / 0.54 | 0.57 / **0.79** / **0.73** |
| Spatial covariance (tangent) | 0/3 · 1/3 | 5/12 | 0.69 / **0.90** / **0.76** | 0.61 / 0.62 / 0.55 | 0.65 / 0.64 / **0.76** | 0.66 / 0.73 / 0.36 | **0.85** / 0.66 / 0.58 | 0.62 / **0.77** / **0.73** |
| Regional power & band ratios | 1/3 · 1/3 | 2/12 | 0.62 / 0.73 / 0.70 | 0.61 / **0.82** / 0.33 | **0.71** / 0.70 / 0.63 | 0.52 / 0.55 / 0.37 | **0.80** / 0.70 / 0.67 | 0.56 / **0.79** / 0.72 |
| Classical microstates | 0/3 · 1/3 | 2/12 | 0.52 / 0.69 / **0.72** | 0.52 / 0.59 / 0.43 | 0.66 / 0.54 / **0.79** | 0.62 / 0.43 / 0.55 | **0.67** / 0.51 / 0.56 | 0.59 / 0.67 / 0.40 |

*Bold AUC values in Part A indicate $p < 0.05$ (1,000 segment-reassignment permutations). Positive control (eyes closed vs. eyes open on a held-out anchor): microstate topographies AUC 0.94–1.00; band power and covariance 0.96–1.00; classical microstates 0.82–1.00.*

| Part B1. Clinical ablation ($n = 6$, difference-whitened) | R1 | R2 | R3 | C1 | C2 | C3 | Group $p$ | Dir. $p$ | Sign 6/6 | LOO blocks (R / C) |
|---|---|---|---|---|---|---|---|---|---|---|
| Full matrix P (diagonal + off-diagonal) | +0.17 | +0.21 | +0.30 | -0.39 | -0.02 | -0.59 | 0.05 | 0.031 | yes | 8/8 · 1/7 |
| Off-diagonal P only (topography rotations) | +0.24 | +0.34 | +0.12 | -0.40 | +0.03 | -0.74 | 0.05 | 0.031 | no | 8/8 · 3/7 |
| Diagonal P only (resting PC variances) | -0.09 | +0.02 | +0.54 | -0.28 | +0.08 | +0.15 | 0.30 | 0.16 | no | 6/8 · 4/7 |
| Graded shares on $K = 4$ maps | -0.03 | -0.04 | +0.41 | -0.25 | -0.13 | -0.61 | 0.05 | 0.19 | no | 5/8 · 0/7 |
| Graded shares on $K = 5$ maps | +0.22 | +0.26 | +0.32 | -0.28 | -0.20 | -0.58 | 0.05 | 0.06 | yes | 7/8 · 0/7 |
| Graded shares on $K = 6$ maps | -0.01 | +0.23 | +0.31 | -0.24 | -0.24 | -0.56 | 0.05 | 0.06 | no | 7/8 · 1/7 |
| Graded shares on $K = 7$ maps | -0.00 | +0.20 | +0.31 | -0.21 | -0.20 | -0.60 | 0.05 | 0.06 | no | 7/8 · 1/7 |
| Graded shares on $K = 8$ maps | -0.04 | +0.19 | +0.30 | -0.26 | -0.18 | -0.62 | 0.05 | 0.09 | no | 6/8 · 1/7 |
| Graded expression on $K = 4$ maps | -0.03 | -0.11 | +0.41 | -0.27 | -0.04 | -0.69 | 0.10 | 0.22 | no | 5/8 · 1/7 |
| Graded expression on $K = 5$ maps | +0.12 | +0.20 | +0.30 | -0.26 | -0.13 | -0.63 | 0.05 | 0.06 | yes | 7/8 · 1/7 |
| Graded expression on $K = 6$ maps | -0.02 | +0.21 | +0.31 | -0.25 | -0.17 | -0.59 | 0.05 | 0.06 | no | 7/8 · 1/7 |
| Graded expression on $K = 7$ maps | -0.01 | +0.20 | +0.30 | -0.23 | -0.14 | -0.61 | 0.05 | 0.06 | no | 7/8 · 1/7 |
| Graded expression on $K = 8$ maps | -0.03 | +0.19 | +0.30 | -0.26 | -0.14 | -0.62 | 0.05 | 0.09 | no | 6/8 · 1/7 |
| Classical hard labels, $K = 4$ | -0.12 | +0.20 | -0.05 | +0.05 | +0.02 | -0.36 | 0.30 | 0.31 | no | 4/8 · 4/7 |
| Classical hard labels, $K = 5$ | -0.15 | +0.35 | +0.01 | +0.03 | -0.09 | -0.48 | 0.25 | 0.16 | no | 6/8 · 3/7 |
| Classical hard labels, $K = 6$ | -0.05 | +0.16 | -0.13 | -0.09 | -0.21 | -0.45 | 0.10 | 0.19 | no | 4/8 · 0/7 |
| Classical hard labels, $K = 7$ | -0.13 | +0.14 | -0.18 | -0.14 | -0.10 | -0.31 | 0.25 | 0.47 | no | 3/8 · 1/7 |
| Classical hard labels, $K = 8$ | +0.00 | +0.21 | -0.16 | -0.10 | -0.13 | -0.24 | 0.15 | 0.19 | no | 4/8 · 2/7 |

| Part B2. Simulation ablation ($n = 300$, $\delta = 0.3$, $g = 0.2$) | Responder median O [IQR] | Control median O | Complete 3-vs-3 sep. (%) | Exact direction hit (%) |
|---|---|---|---|---|
| Full matrix P | +0.55 [+0.45, +0.64] | +0.005 | 83.2% | 96.1% |
| Off-diagonal P only | +0.57 [+0.46, +0.68] | +0.006 | 80.3% | 94.9% |
| Graded expression (5 true source maps) | +0.67 [+0.53, +0.76] | +0.023 | 72.4% | 92.1% |
| Hard labels (5 true source maps) | +0.73 [+0.58, +0.83] | +0.045 | 73.7% | 96.0% |
| Diagonal P only | +0.64 [+0.48, +0.76] | +0.034 | 59.2% | 90.3% |

| **Part C. Clinical beta-band interpretability (n = 6)** | **Resp. $\lvert r \rvert$** | **Resp. signed r** | **Resp. Moran's I** | **Sim. to C2 $\lvert r \rvert$** | **Single-dipole GOF (R)** | **Untrained LORO (p / C2)** |
|---|---|---|---|---|---|---|
| Microstate P (growing $m_+$) | 0.750 | -0.205 | +0.629 | 0.240 | 88%/99%/98% | p = 0.05 / −1.18 pp |
| Microstate P (shrinking $m_-$) | 0.727 | +0.727 | +0.841 | 0.392 | 95%/98%/96% | (paired in $\Delta$) |
| Spatial covariance (growing) | 0.070 | +0.007 | +0.519 | 0.234 | 78%/31%/98% | — |
| Resting spectral MVPA (raw w) | 0.168 | -0.069 | +0.285 | 0.172 | — | p = 0.55 / +0.07 |
| Resting spectral MVPA (Haufe A) | 0.290 | -0.290 | +0.430 | 0.424 | — | p = 0.40 / +1.21 |
| Gradual spectral MVPA (raw w) | 0.040 | -0.020 | +0.092 | 0.083 | — | p = 0.40 / −0.10 |
| Gradual spectral MVPA (Haufe A) | 0.371 | +0.199 | +0.450 | 0.221 | — | p = 0.50 / −1.54 |
| Gradual beta log-power slope | 0.464 | +0.464 | +0.604 | 0.333 | — | p = 0.85 / +0.78 |
| Gradual normalised beta power slope | 0.464 | +0.464 | +0.604 | 0.333 | — | p = 0.05 / −0.13 |
